# MRI and entorhinal tau PET for three-year risk prediction in preclinical Alzheimer’s disease

**DOI:** 10.64898/2026.12.13.26370358

**Authors:** Alireza Sedghi, Hojjatollah Farahani, Zahra Bahmani Dehkordi

**Affiliations:** Department of Psychology, Tarbiat Modares University, Tehran, Iran; Department of Electrical and Computer Engineering, Tarbiat Modares University, Tehran, Iran

**Author notes:** Correspondence Alireza Sedghi •. Secondary analysis of the A4 trial / ClinicalTrials.gov NCT02008357.

**Keywords:** Preclinical Alzheimer’s disease, magnetic resonance imaging, tau PET, prognosis, risk prediction

## Abstract

**Background:** Do brain scans improve three-year forecasts of clinical progression once cognitive performance and amyloid burden are known? We also asked whether adding entorhinal tau would change whom a study invites for follow-up.

**Methods:** We conducted a post hoc analysis of 1,059 cognitively unimpaired A4 trial participants with elevated amyloid. Progression required a global Clinical Dementia Rating of at least 0.5 at two consecutive visits. We compared models in the same participants across five test folds. We assessed probability error, risk ranking, calibration and hypothetical invitations at fixed capacity.

**Results:** By three years, 104 participants had confirmed progression. With features learned from magnetic resonance imaging (MRI), the change in the index of prediction accuracy was −0.24 percentage points (conditional 95% interval adjusted for nine comparisons, −0.95 to +0.42). All nine adjusted intervals for changes in probability accuracy included zero. Among 358 participants with tau positron emission tomography (PET), 47 progressed by three years. Adding entorhinal tau to a Cox model that included subjective cognitive concerns and omitted treatment assignment raised concordance from 0.714 to 0.775. For this difference of +0.061, the conditional 95% interval was +0.002 to +0.136 after adjustment for nine comparisons and −0.003 to +0.144 after adjustment for 18 across both metrics. The two lists shared 154 of 180 invitees. All 33 events on the reference list occurred among the shared invitees. Five events among the 26 new invitees brought the total to 38 with tau. The Kaplan–Meier risk difference was +2.94 percentage points (paired pointwise 95% interval −0.13 to +5.89 after reselection).

**Conclusions:** Entorhinal tau contributed most clearly to estimated risk ranking in Cox models. At fixed capacity, adding tau replaced 26 of the 180 names. Estimated probability error changed little with the tested MRI features.

Data came from ACTC A4/LEARN, supported by NIA/NIH, Eli Lilly, the Alzheimer’s Association, GHR Foundation and philanthropic donors.

## Introduction

Suppose an older adult has elevated brain amyloid but performs normally on cognitive tests. How much more can a scan tell us about the chance of clinical progression over the next three years? The A4 trial followed people who faced this question [1]. For a test to improve a forecast, it must add information beyond what we already know about that person.

A4 and LEARN investigators linked amyloid and tau to later decline and studied the prognostic value of plasma biomarkers and self-reported cognitive concerns [2,3,4]. A multicohort study examined plasma phosphorylated tau 217 (p-tau217) and tau positron emission tomography (PET), including their use in sequence to select trial participants [5]. These studies used different populations, outcomes, follow-up periods and starting models. Comparing their performance estimates cannot tell us whether adding a measurement changes who ranks highest, how accurately we estimate risk or whom we would invite for follow-up. Even models with similar overall discrimination can assign different probabilities to the same person [6].

The starting model matters particularly for magnetic resonance imaging (MRI). An image may capture a feature associated with progression that cognitive scores and amyloid burden already partly reflect. A survival analysis in the Rotterdam Study illustrates how imaging and genetic prediction depend on the population and the comparison model [7]. We examined both features learned directly from images and regional volumes measured independently of the image network.

We asked whether adding MRI to clinical assessment and quantitative amyloid improves three-year predictions of confirmed clinical progression. We also examined regional MRI volumes, amyloid images, plasma p-tau217 and entorhinal tau PET. Our contribution was to follow the same prediction through three questions within each matched comparison. Did the estimated probabilities become more accurate? Did the order of risk better reflect who progressed sooner? For tau, would a study with a fixed number of places invite different people and observe more events?

## Methods

### Design, source population and analysis history

We conducted a post hoc prognostic analysis of de-identified data from A4, a multicenter trial that randomly assigned cognitively unimpaired adults aged 65–85 years with elevated amyloid to solanezumab or placebo [1]. We included only A4 participants and excluded the companion LEARN cohort. The trial registration (ClinicalTrials.gov NCT02008357) covers the parent trial. We used the available cohort for this secondary analysis, which had no prospective registration or sample-size calculation. Earlier analyses of the same outcomes informed model development and the choice of the entorhinal region. We fixed the evaluation folds before fitting the models described below.

We required a global Clinical Dementia Rating (CDR) of zero at baseline, linked MRI and amyloid measurements within the eligible time window, a subsequent CDR assessment and an MRI that passed automated quality checks (Figure 1). We used the same participants, outcomes and folds for each model and its extended version. When a measurement was unavailable, we restricted that comparison to participants with the measurement. We did not impute entire modalities. Supplement 1 gives the analysis definitions and Supplement 2 reports sensitivity analyses. Supplement 4 maps the report to TRIPOD+AI [8] and STROBE.

**Figure 1.**
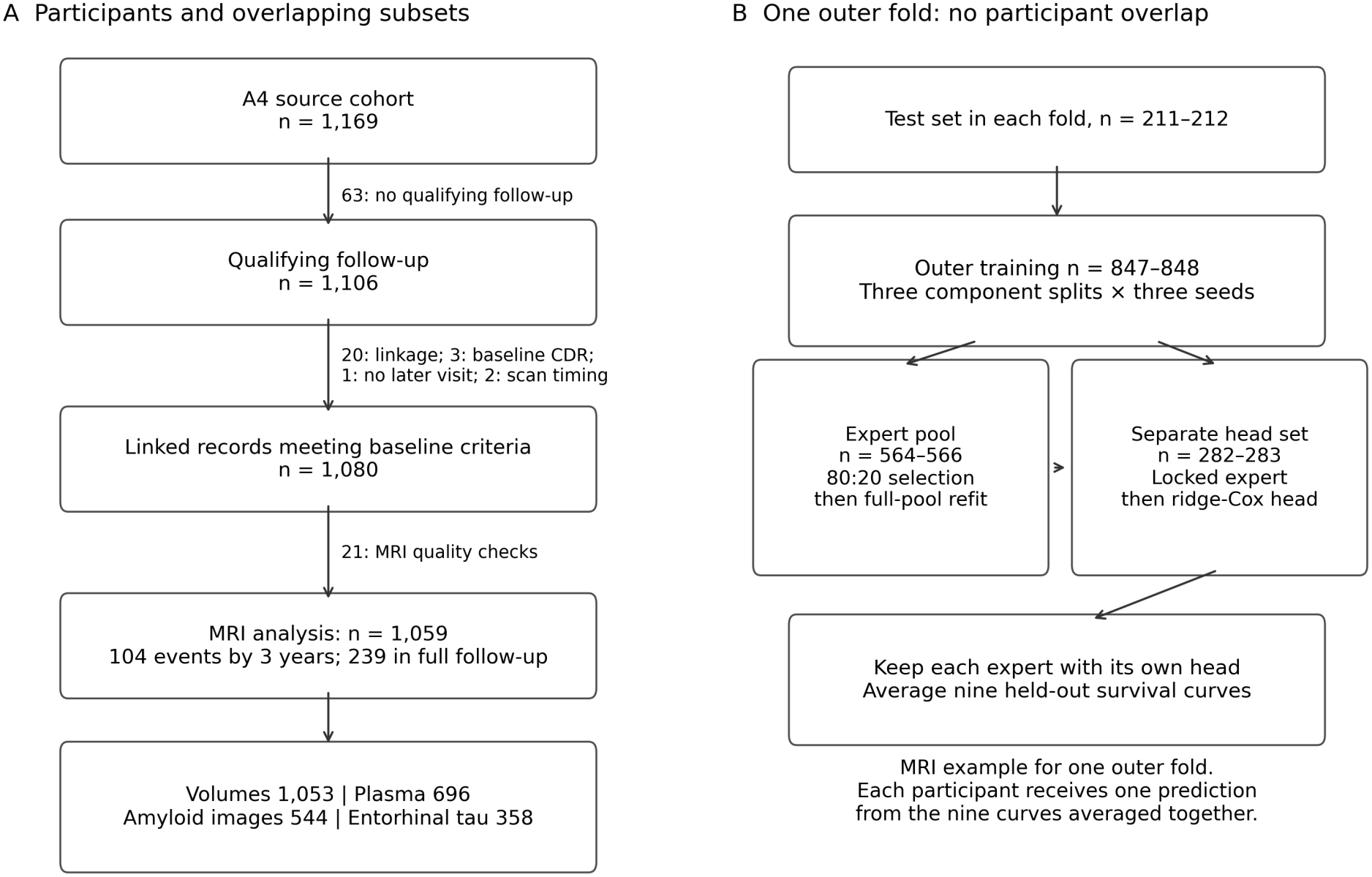
From enrollment to prediction. Panel A traces the A4 cohort and the overlapping measurement subsets. Of the 64 people without qualifying follow-up, 63 were excluded at screening and one after linkage. Panel B shows one MRI fold. Each network and its Cox model use separate training groups. Three splits and three seeds give nine survival curves per test participant. We averaged these curves and assessed progression by three years.

### Time origin, outcome and predictor timing

We set time zero at randomization for every participant. The baseline window ran from 183 days before randomization through that day. Both MRI and amyloid PET had to fall within it. We used the latest eligible cognitive and plasma measurements. Of the 358 tau scans, 340 preceded randomization and 18 took place on the same day. The median interval was 12 days. All predictors were available by time zero.

We defined progression as a global CDR of at least 0.5 at two successive assessments on different dates [9]. We dated the event at the second assessment, when we could confirm the change. The endpoint measures sustained clinical change, distinct from a diagnosis of Alzheimer’s dementia. We counted duplicate records on the same day once and excluded conflicting records when constructing the endpoint. For participants without confirmation, we censored follow-up at the last valid CDR assessment within 1,640 days. The median time between visits was 418 days and the median time from the first positive assessment to confirmation was 417 days. We fitted models with follow-up through day 1,640 and evaluated three-year forecasts at day 1,095.75.

The clinical model included age, sex, education, APOE ε4 carrier status, the baseline Preclinical Alzheimer’s Cognitive Composite (PACC), the Mini-Mental State Examination (MMSE) and treatment assignment. PACC measures memory, processing speed and global cognition [10]. We examined overlap with MMSE in sensitivity analyses. We expressed amyloid burden on the Centiloid scale supplied by the study [11] and log-transformed plasma p-tau217 measured with the Lilly assay. For tau PET, we averaged left and right entorhinal flortaucipir standardized uptake value ratios (SUVRs), with the cerebellar crus as the reference. We chose this region post hoc.

To model invitations before treatment allocation, we replaced treatment assignment with the participant’s Cognitive Function Index (CFI) score. This score ranges from 0 to 15 and records subjective cognitive concerns. All 358 screening scores were available 41–181 days before randomization (median 86 days). We verified the participant, visit and date for each record. This reference contained eight predictors including Centiloid. We added only entorhinal tau. For the placebo analysis, we used the same held-out predictions without refitting. In a separate MRI comparison we summed left and right NeuroQuant volumes for each of 23 regions or compartments and divided each sum by intracranial volume. We required an exact scan-date match and a complete set of valid ratios.

### How we trained and tested the image models

We corrected MRI intensity bias with N4 and registered images nonlinearly to MNI152NLin2009cAsym with ANTs [12,13]. We used a 128^3^ grid with 1.5-mm spacing. Within the template brain mask, we clipped intensities at the 0.5th and 99.5th percentiles and standardized each image. We set voxels outside the mask to zero. We required valid geometry, finite values, template correlation ≥0.40, coverage ≥0.75 and a positive Jacobian fraction ≥0.99. We used Jacobians only for quality control. We resampled amyloid images to the same grid, retaining the supplied intensities without further per-scan standardization. The image model used spatial patterns. The tabular model used Centiloid to quantify amyloid.

We trained separate three-dimensional convolutional neural networks (CNNs) from scratch for MRI and amyloid images. Each custom residual network combined four spatial scales into a 128-dimensional representation and estimated the conditional hazard in nine successive time intervals [14]. We chose the learning rate and training duration within the image training set. During MRI training we applied small translations and added low-amplitude noise. We used no test-time augmentation or synthetic participants. Supplement 1, section S2, specifies the architecture, parameter count, AdamW settings, interval boundaries, stopping rules and software versions.

We divided participants into five outer folds, stratified by event status and treatment (split seed 20261003). We held one fold out for testing and made three splits of the remaining participants. For each split, about two thirds trained the image network (the expert) and one third fitted the model that combined image scores with clinical predictors (the fusion head). Within the expert group, an 80:20 split determined learning rate and duration. We then refitted the expert on its full group and froze it before generating features for the head and test groups. We checked that these three groups shared no participants within a pairing. We repeated each split with seeds 13, 29 and 47. This gave 45 experts per modality across five folds. For each test participant we averaged the nine survival curves, keeping each expert with its own head.

Each head used a ridge-penalized Cox model (α=10, Breslow ties). Its three image predictors were negative log survival at 1.5, 2.25 and 3 years. Reference and extended heads used the same training rows and preprocessing rules. For tabular models we used the full eligible outer training set. Three inner folds compared α values of 0.1, 1 and 10 using the integrated Brier score (IBS). The one-standard-error rule favored stronger regularization. We used random survival forests for a nonlinear comparison with and without tau. Neither regional volumetry nor the CFI comparison required CNN retraining. We fitted imputation, scaling and model selection within training partitions and kept the test predictions unchanged. Supplement 2 reports alternative penalties, effective degrees of freedom and ways of pooling scores.

### Performance, calibration and uncertainty

Our primary measure was the IBS, which integrates squared probability errors over nine equally spaced times from day 365 to day 1,095.75 [15]. Lower scores indicate smaller errors. We estimated inverse probability of censoring weights (IPCW) in the training data. A person censored before a given time contributed zero weight at that time. Uno concordance measures how often the participant who progressed sooner had the higher predicted risk among comparable pairs [16]. We averaged fold results in proportion to test-fold size. To express error relative to a Kaplan–Meier forecast from the matched training data, we calculated the index of prediction accuracy (IPA) as 1 − IBS_model_/IBS_null_ [17]. An increase of one percentage point means an error reduction equal to 1% of the null model’s error. Positive changes in IPA and concordance favor the added measurement. Supplement 1, section S2, gives the formulas.

We resampled participants within each outer fold 20,000 times for each of the nine comparisons. We paired the two predictions for each participant and held fitted models, folds and training censoring weights fixed. We calculated nominal 95% percentile intervals and Bonferroni-adjusted intervals for nine comparisons per metric. A second adjustment covered all 18 comparisons across IPA and concordance. The change in IBS expresses the same probability error on its original scale. For concordance we required comparable weighted pairs in every fold. We report the number of usable draws and alternative summaries that use all draws.

To assess three-year calibration, we regressed the observed outcome on the logit of held-out risk using censoring-weighted logistic regression [18]. We estimated the intercept and slope together, then fixed the slope at one to estimate calibration-in-the-large. We also calculated the ratio of observed to expected events. We used 2,000 paired resamples within folds for conditional intervals and plotted pooled calibration curves alongside the risk distributions. We report the original predictions and fold estimates. We examined retrospective sample-size scenarios across levels of signal strength and model complexity [19].

### Research-invitation scenarios and supporting analyses

For the CFI comparison, we first asked whom a study would invite above a fixed three-year risk threshold. We evaluated thresholds of 5%, 10%, 15%, 20%, 25% and 30% using decision curves [20]. At threshold p, net benefit per 100 candidates equaled 100 × [weighted true positives − weighted false positives × p/(1−p)]/n. We weighted confirmed events by the inverse training estimate of censoring survival at the event and known event-free observations by the inverse at the horizon. Those censored earlier received zero weight. We calculated pointwise paired intervals and intervals adjusted over all six thresholds.

We then fixed the number of invitations. Each rule selected the highest-risk half, third or quarter of each test fold, rounding up. We estimated three-year Kaplan–Meier risk among those selected. In each paired bootstrap draw, we ranked participants again and rebuilt both lists. A secondary analysis kept membership fixed. We examined all three capacities in the full trial mix and among placebo recipients, giving six scenarios. For an illustrative trial-size calculation we assumed equal allocation, a hazard ratio of 0.70, 80% power and two-sided α=0.05 [21].

We varied endpoint timing, the Brier score window, censoring assumptions, scanner manufacturer, feature precision (FP32), score scaling, head complexity and pooling of out-of-fold predictions. We also examined subgroups. We modeled longitudinal PACC with participant-specific intercepts and time slopes, adjusting for treatment, time, their interaction and clinical predictors. For regional associations we stratified Cox models by manufacturer, adjusted for log intracranial volume and used Holm correction for three regions. Supplement 2, Tables S1–S12, pairs the methods with the estimates.

### Patient and public involvement

We found no record of direct patient or public involvement in designing, analyzing or writing this secondary study. This statement applies to the secondary analysis only.

### AI-assisted research and writing

GPT (OpenAI ChatGPT/Codex) assisted with statistical analysis, coding, drafting and language editing. Humanizer and AI Humanizer suggested wording. The authors are responsible for reviewing the analyses and the final text.

## Results

### Participants, available measurements and confirmed events

Of 1,169 A4 participants, 63 lacked qualifying follow-up at screening. Linkage excluded 20, baseline CDR excluded three, one had no later visit after linkage and two fell outside the scan window. Of the remaining 1,080, 21 failed MRI quality checks, leaving 1,059 participants (Figure 1). Mean age was 71.9 years. The cohort included 631 women and 626 APOE ε4 carriers. Over a median potential follow-up of 3.92 years by reverse Kaplan–Meier estimation, 239 participants had confirmed progression. We observed no confirmed events by one year, five by two years and 104 by three years. At three years, 146 participants had been censored earlier and 809 remained at risk.

The subsets overlapped. We had usable amyloid images for 544 participants, plasma p-tau217 for 696, entorhinal tau for 358 and complete regional MRI measurements for 1,053 (Table 1). The source imaging list lacked 227 participants and 288 arrays contained nonfinite values before resampling. We excluded these arrays without replacing values. The group with usable images included 159 men among 544 participants, compared with 269 among the other 515. Overall, 1,000 of 1,059 participants were White. Supplement 1 reports standardized differences and follow-up for each subset.

**Table 1.** Baseline characteristics and confirmed progression by measurement group.

| **Characteristic** | **MRI cohort** | **Amyloid images** | **Plasma** | **Tau PET** |
|---|---|---|---|---|
| Participants, n | 1059 | 544 | 696 | 358 |
| Confirmed events by year 3 | 104 | 50 | 69 | 47 |
| Events over full follow-up | 239 | 112 | 166 | 92 |
| Age (years) | 71.9 (4.8) | 71.6 (4.7) | 72.1 (4.9) | 72.2 (4.8) |
| Years of education | 16.6 (2.8) | 16.3 (2.7) | 16.7 (2.7) | 16.1 (2.9) |
| PACC at baseline | -0.3 (2.7) | -0.1 (2.6) | -0.0 (2.7) | -0.5 (2.8) |
| MMSE at baseline | 28.8 (1.3) | 28.8 (1.2) | 28.8 (1.3) | 28.6 (1.3) |
| Amyloid (Centiloids) | 66.0 (32.8) | 65.7 (32.7) | 69.1 (32.8) | 63.4 (31.5) |
| Women | 631 (59.6%) | 385 (70.8%) | 412 (59.2%) | 204 (57.0%) |
| APOE ε4 carriers | 626 (59.1%) | 318 (58.5%) | 426 (61.2%) | 206 (57.5%) |
| Assigned to solanezumab | 517 (48.8%) | 261 (48.0%) | 337 (48.4%) | 176 (49.2%) |

Values are means (standard deviations) or counts, with percentages where shown. Groups overlap. All listed baseline values were complete. MRI, magnetic resonance imaging. PET, positron emission tomography. PACC, Preclinical Alzheimer’s Cognitive Composite. MMSE, Mini-Mental State Examination. APOE, apolipoprotein E. Regional volumes were available for 1,053 people.

Each MRI expert was refitted on 564–566 people with 127–128 events over full follow-up, including 49–63 by three years. Each corresponding fusion head used 282–283 other participants. The original component-specific tau heads used 79–109 participants with 18–29 events.

### Added probability accuracy and risk ranking

Adding learned MRI features changed the IBS from 0.04030 to 0.04040. The small increase in error corresponded to a change in IPA of −0.24 percentage points (conditional 95% interval adjusted for nine comparisons, −0.95 to +0.42). Concordance changed little. With regional volumes the estimate was +0.29 points (−4.63 to +5.12) in the 1,053 participants with complete measurements (Table 2).

**Table 2.**
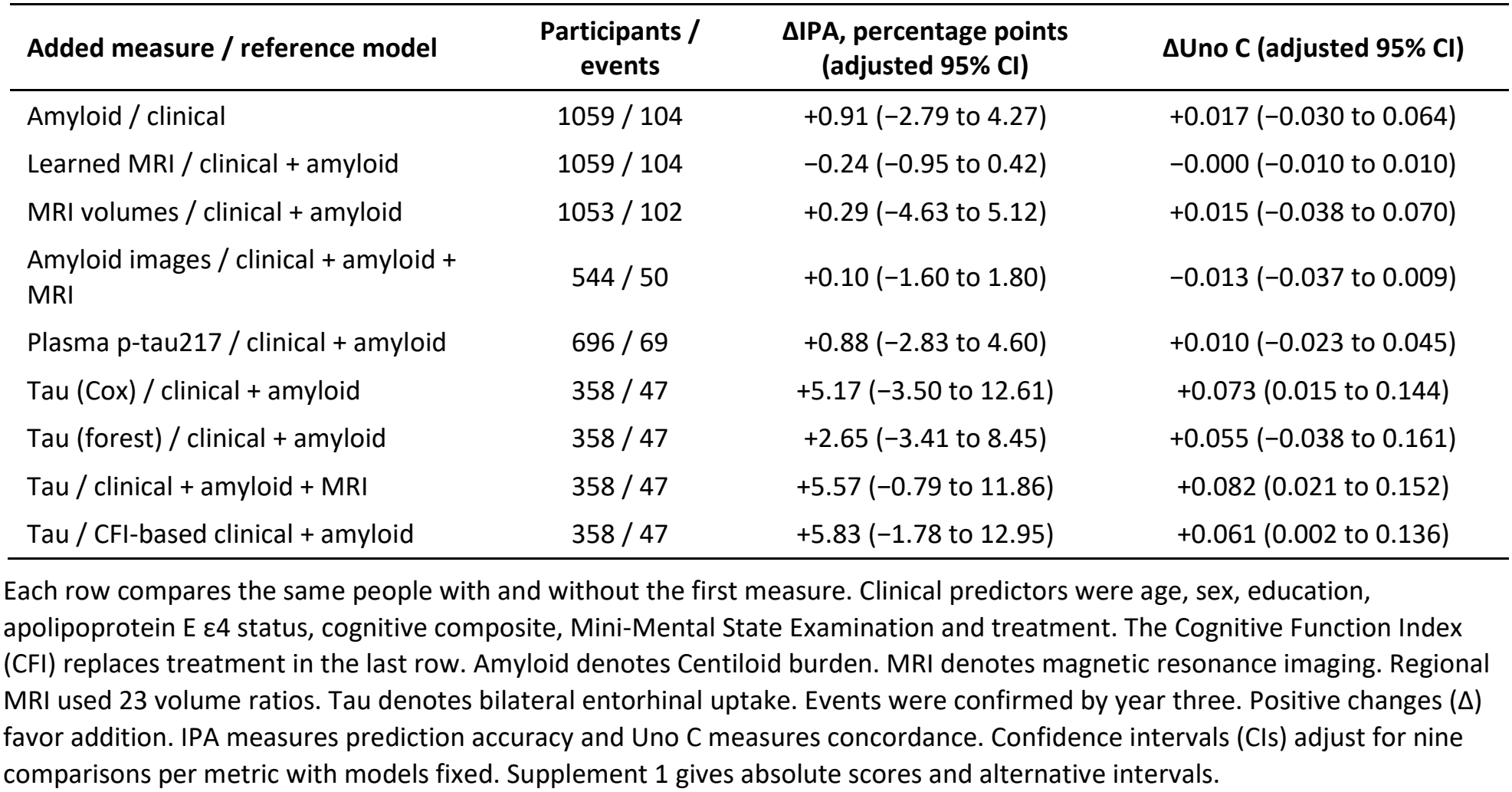
Changes in probability accuracy and risk ranking after adding each measurement.

| **Added measure / reference model** | **Participants / events** | **ΔIPA, percentage points (adjusted 95% CI)** | **ΔUno C (adjusted 95% CI)** |
|---|---|---|---|
| Amyloid / clinical | 1059 / 104 | +0.91 (−2.79 to 4.27) | +0.017 (−0.030 to 0.064) |
| Learned MRI / clinical + amyloid | 1059 / 104 | −0.24 (−0.95 to 0.42) | −0.000 (−0.010 to 0.010) |
| MRI volumes / clinical + amyloid | 1053 / 102 | +0.29 (−4.63 to 5.12) | +0.015 (−0.038 to 0.070) |
| Amyloid images / clinical + amyloid + MRI | 544 / 50 | +0.10 (−1.60 to 1.80) | −0.013 (−0.037 to 0.009) |
| Plasma p-tau217 / clinical + amyloid | 696 / 69 | +0.88 (−2.83 to 4.60) | +0.010 (−0.023 to 0.045) |
| Tau (Cox) / clinical + amyloid | 358 / 47 | +5.17 (−3.50 to 12.61) | +0.073 (0.015 to 0.144) |
| Tau (forest) / clinical + amyloid | 358 / 47 | +2.65 (−3.41 to 8.45) | +0.055 (−0.038 to 0.161) |
| Tau / clinical + amyloid + MRI | 358 / 47 | +5.57 (−0.79 to 11.86) | +0.082 (0.021 to 0.152) |
| Tau / CFI-based clinical + amyloid | 358 / 47 | +5.83 (−1.78 to 12.95) | +0.061 (0.002 to 0.136) |

Each row compares the same people with and without the first measure. Clinical predictors were age, sex, education, apolipoprotein E ε4 status, cognitive composite, Mini-Mental State Examination and treatment. The Cognitive Function Index (CFI) replaces treatment in the last row. Amyloid denotes Centiloid burden. MRI denotes magnetic resonance imaging. Regional MRI used 23 volume ratios. Tau denotes bilateral entorhinal uptake. Events were confirmed by year three. Positive changes (Δ) favor addition. IPA measures prediction accuracy and Uno C measures concordance. Confidence intervals (CIs) adjust for nine comparisons per metric with models fixed. Supplement 1 gives absolute scores and alternative intervals.

The estimated change in IPA was +0.10 points for amyloid-image features and +0.88 points for plasma p-tau217. Both adjusted intervals included zero (Table 2). Each estimate compares the two models in the subset with the relevant measurement. Supplement 1, section S3, reports absolute scores, changes in IBS, concordance, dynamic area under the curve and bootstrap results. In 358 participants with tau PET, 47 had confirmed progression by three years. Adding entorhinal tau to the model with CFI and without treatment assignment increased Uno concordance from 0.714 to 0.775. The difference was +0.061 (adjusted interval +0.002 to +0.136 for nine comparisons and −0.003 to +0.144 for 18). The two other Cox comparisons retained positive intervals under both adjustments. The forest interval included zero (Figure 2).

**Figure 2.**
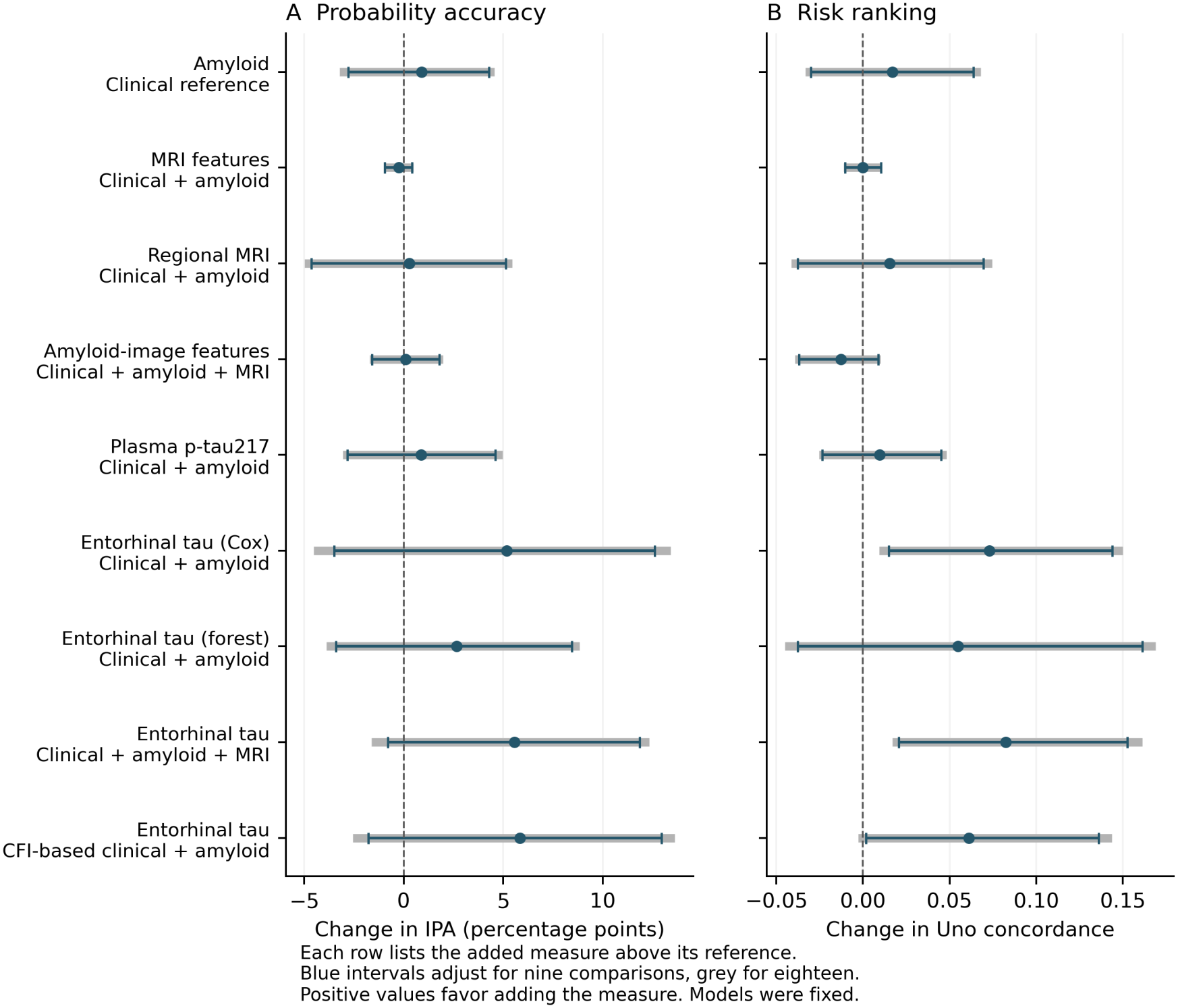
Changes in probability accuracy and risk ranking. Each row gives the added measure above its reference. Positive values favor adding the measure. Blue intervals adjust for nine comparisons per metric and gray intervals for 18 across both metrics. We held the fitted models fixed in paired resampling. IPA denotes index of prediction accuracy. The Cognitive Function Index (CFI) replaces treatment assignment in the last reference.

All 20,000 draws yielded an IBS. For the tau analyses, 330 draws lacked comparable pairs in at least one fold, leaving 19,670 concordance estimates. Supplement 1, section S3, gives the counts for every comparison and Supplement 2 reports alternatives using all draws. Before adjustment, the intervals for adding tau to the MRI and CFI references favored higher IPA. After adjustment for nine comparisons, all IPA intervals included zero.

### Calibration and invitation policies

For the clinical and amyloid model the calibration slope was 0.99 (95% interval 0.70 to 1.31). With MRI it was 0.96 (0.68 to 1.28). Both observed-to-expected ratios were 1.00. In the CFI comparison the slope changed from 1.10 to 1.15 with tau, with no clear improvement in calibration. Figure 3 shows the held-out probabilities before any recalibration. Supplement 1, section S4, gives all intercepts, slopes, ratios and fold estimates.

**Figure 3.**
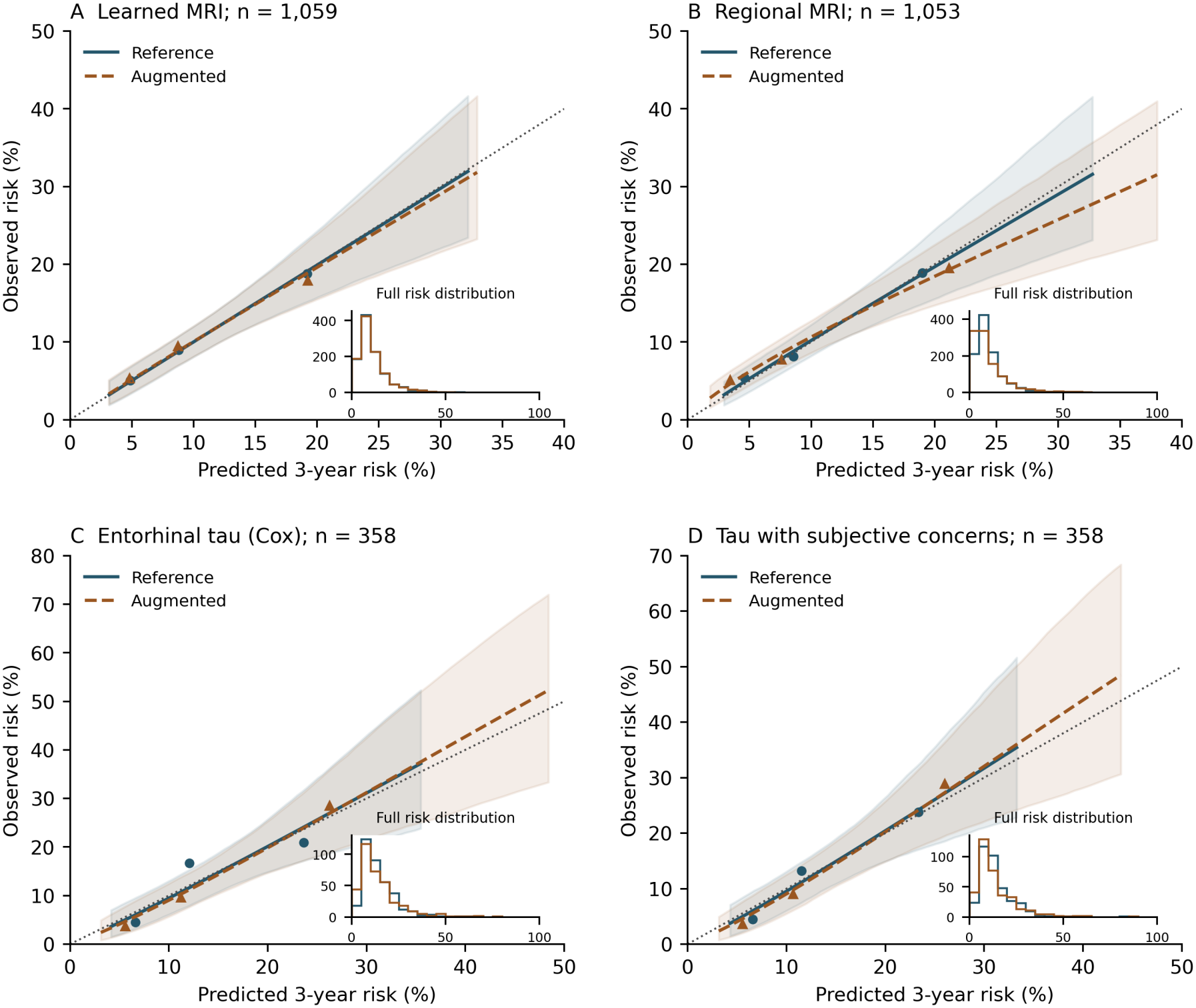
Predicted and observed three-year risks. Solid and dashed lines show the reference and extended models over the central 95% of each risk distribution. Shading gives pointwise 95% bootstrap bands. The diagonal marks ideal calibration. Circles and triangles summarize three risk groups. Insets show the full distribution of held-out risks. Supplement 1 gives the calibration estimates.

At a 10% risk threshold, adding tau increased estimated net benefit from 6.18 to 6.76 true-positive equivalents per 100 candidates. The difference was 0.58 (six-threshold-adjusted interval −1.35 to +2.42). At half capacity, each rule selected 180 participants, with 154 in common. All 33 events in the original list occurred in the shared group. The 26 people invited only by the tau rule had five events, bringing the total to 38. Estimated three-year risk rose from 19.4% to 22.4%. The difference using unrounded estimates was +2.94 percentage points (paired reranked 95% interval −0.13 to +5.89, six-scenario interval −1.09 to +7.26).

Among placebo recipients, each half-capacity list included 91 participants and 19 events. The projected number randomized in the illustrative trial was 1,260 without tau and 1,278 with tau. Figure 4 and Supplement 1, section S5, show all thresholds and capacities, risk groups and trial-size scenarios.

**Figure 4.**
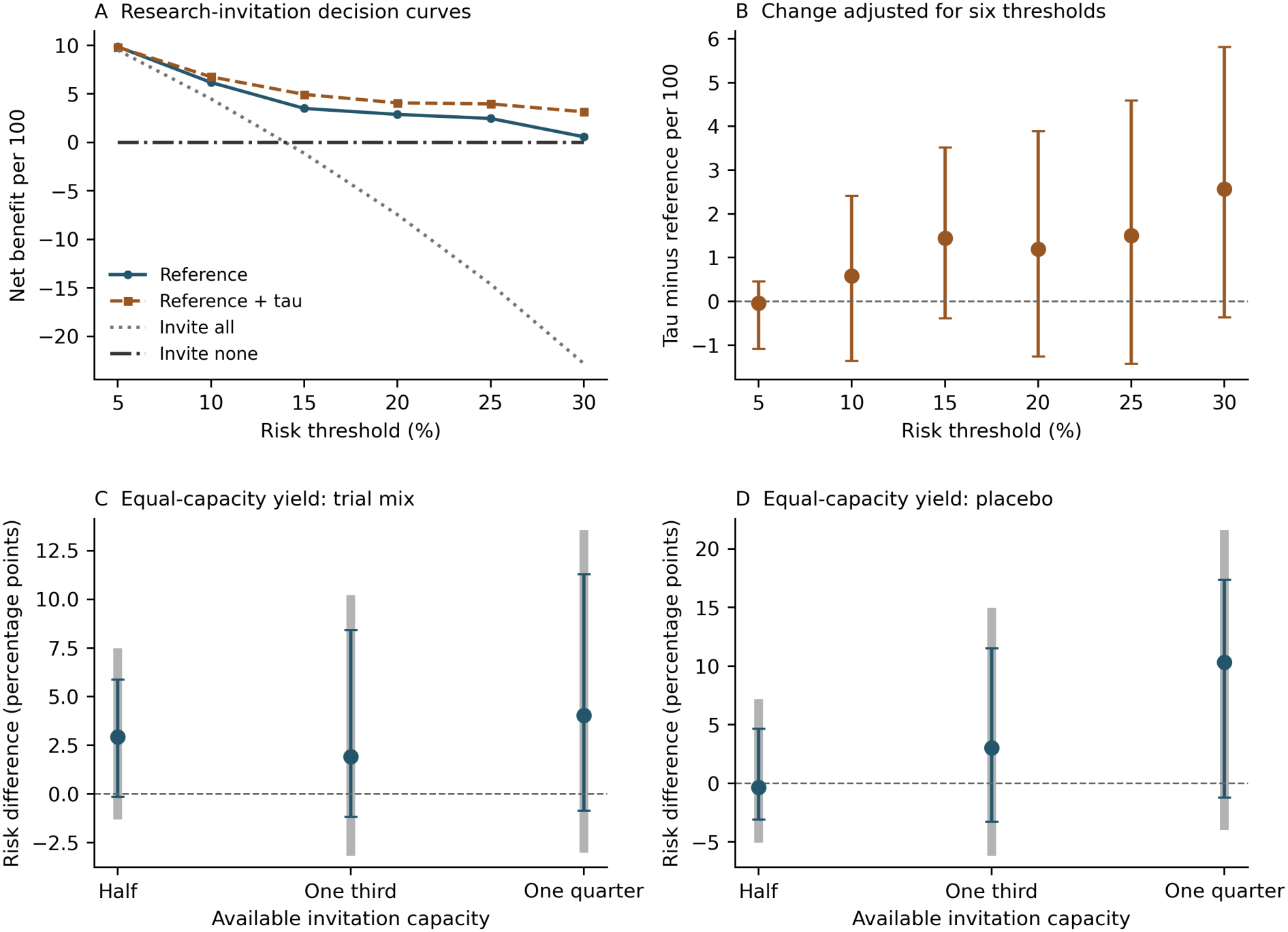
How tau changes research invitations. Panels A and B show net benefit per 100 candidates and the difference adjusted over six thresholds. Panels C and D show differences in Kaplan–Meier risk at equal capacity in both trial arms together and in the placebo group. We ranked participants again in each paired bootstrap sample. Thin blue intervals are nominal 95% intervals. Thick gray intervals adjust over six scenarios.

### Supporting analyses

In 1,049 participants, annual PACC change per standard deviation of predicted risk was −0.309 for the reference model and −0.293 for the MRI model. Both risk scores were associated with faster cognitive decline. Larger hippocampal volume was associated with lower progression risk (adjusted hazard ratio 0.72 per standard deviation of log volume, 95% interval 0.60–0.87). The regional panel did not show a clear improvement in prediction. Supplement 2, Tables S3 and S5, gives the estimates and intervals for both analyses.

Varying endpoint timing, follow-up, censoring, scanner manufacturer, numerical precision and head tuning produced no consistent improvement from the images. A model using limited deformation summaries increased prediction error. Supplement 2, Tables S4–S9 and S11–S12, gives the estimates and separate adjustments.

We compared plasma and tau directly in 220 people with both measurements. Of these, 26 progressed by three years. The difference in concordance for tau versus plasma was −0.013 (four-comparison-adjusted interval −0.086 to +0.059). Neither concordance nor probability error distinguished the two tests clearly. Only 25,085 of 40,000 draws supported concordance in every fold. An alternative calculation retaining all draws gave the same interpretation (Supplement 2, Table S10).

## Discussion

### What changed when we added a measurement?

When a study has 180 places, what does a better risk ranking change? In A4, adding tau changed 26 invitations. Five people on the new part of the list progressed by three years, compared with none of the people they replaced. This comparison connects a change in concordance to the people a study would actually select. It also explains why the three measures of performance tell different parts of the story. The principal MRI comparison showed little change in probability error. The clearest additional information from tau concerned the order of risk in the Cox models.

Hippocampal volume helps explain the difference between association and prediction. Larger volumes were associated with a lower rate of progression, and higher predicted risk tracked subsequent cognitive decline. For a person whose cognitive scores and amyloid burden are already known, however, only information beyond those measures can improve the forecast. Adding image features changed the IBS by about one ten-thousandth. Regional volumes provided a second way to examine the anatomy without relying on what a network could learn from registered images. They gave a less precise estimate. Varying the prediction horizon, censoring model, scanner grouping or penalty did not reveal a consistent gain.

The index of prediction accuracy puts the error reduction on a common scale relative to the null forecast [17]. In a diagnostic study of deep vein thrombosis, models with similar overall performance assigned different probabilities to individual patients [6]. Our comparison changes the measurement available to a model and then follows the change from probability error to the invitation list.

### How this finding relates to earlier biomarker studies

In A4 and LEARN, plasma biomarkers improved some forecasts in separate groups over 240 weeks using a change in global CDR as the endpoint [3]. A multicohort study examined plasma and tau PET against cognitive decline and mild cognitive impairment and considered sequential selection for trials [5]. We asked what an extra measurement contributes to a three-year forecast of progression confirmed at a second visit. That distinction matters. The median time to confirmation was more than a year, and only five events had been confirmed by year two. Early in follow-up, even a low-risk forecast therefore incurs little average error. The later-window and final-horizon analyses help separate this feature of the endpoint from the contribution of the images.

Participants’ reports of cognitive change offer a low-burden starting point for prognosis [4]. With these reports and without treatment assignment, adding tau raised concordance by 0.061. This means the model more often placed the person who progressed sooner above the other member of a comparable pair. The interval included zero when we adjusted across both metrics. A value of 0.775 describes pairwise ordering and cannot be read as the fraction of people correctly diagnosed. In the two other Cox comparisons the intervals stayed positive, whereas the forest estimate was less precise. In the only direct plasma–tau comparison, the same 220 people supplied both measurements and neither test had a clear advantage. The larger, partly overlapping subsets answer different questions.

### Why a change in ranking may leave the invitation list largely unchanged

A model can move someone above a neighbor in the risk ranking even if both people remain on the same side of an invitation threshold. Concordance credits a correctly ordered pair wherever it occurs. A fixed list changes only at its boundary. Here, 154 of the 180 names stayed on the list. Keeping membership fixed gave an interval of +0.52 to +5.77 percentage points for the difference in estimated risk. Rebuilding the lists in each sample widened it to −0.13 to +5.89. The second analysis captures the uncertainty a study faces when choosing a new group. The raw counts and Kaplan–Meier estimates also differ because follow-up ended early for some invitees.At a 10% threshold, the decision rule assigns a false invitation one ninth the weight of a true one. The gain of 0.58 per 100 is a weighted estimate and does not count people who benefited from testing. At half capacity in the placebo group, both lists contained 19 events, and the trial illustration projected similar sample sizes. Calibration answers a further question. A slope near one suggests that predicted risks have roughly the right spread, whereas an observed-to-expected ratio near one indicates agreement on average. Neither implies that every individual probability is accurate. For prevention studies, the choice of metric should follow the intended use of the test.

### Limitations and next steps

The A4 cohort was highly educated, predominantly White and selected for elevated amyloid. Missing modalities further narrowed the comparisons. We could not determine the reason for the sex imbalance in usable amyloid images or whether nonfinite values lay only in the background. Without validated source-space masks, we did not attempt to recover excluded arrays. We also could not verify equivalence of the source intensities to SUVR or Centiloid. The source did not document the NeuroQuant version. Automated MRI checks did not include complete independent visual review.

Training from scratch in small groups and excluding deformation fields from intensity channels may have limited what the network learned. We cannot disentangle these effects from overlap with existing predictors. The work did not include a matched pretrained or native-space network.

Sixty-four people lacked qualifying follow-up across the two screening stages. Censoring weights cannot rule out dropout related to unmeasured risk, and incomplete death records precluded reliable competing-risk analysis. Confirmation depends on visit timing. Earlier outcome-informed choices, post hoc region selection and sparse tau events limit inference. The comparisons share participants. The intervals condition on fitted models, and neither adjustment accounts for all prior choices or repeating development. We specified no equivalence margin, so intervals containing the ideal slope cannot establish equivalent calibration. The regional panel and the learned features also have different precision. Sample-size requirements depend on signal and complexity [19,22,23]. Training-event counts and effective degrees of freedom cannot establish adequate power. Reporting under TRIPOD+AI does not itself establish low risk of bias under PROBAST+AI [24].

We did not repeat the entire development process or evaluate the models in an independent population. These post hoc comparisons cannot establish clinical benefit or guide individual care. The invitation scenarios did not measure patient outcomes, changes in care, acceptability, distress, scan costs or disclosure burden. The illustrative trial calculation omitted accrual, recruitment losses and competing events. An independent study should specify the reference, region, endpoint and invitation rule in advance, repeat model development where appropriate and measure the burden and acceptability of testing alongside event yield.

## Conclusions

In cognitively unimpaired A4 participants with elevated amyloid, the tested MRI features added little to the three-year forecast. Entorhinal tau improved estimated risk ranking in the Cox models. At a fixed capacity, that change translated into five additional observed events among 180 invitees, with uncertainty spanning no gain in estimated risk. Evaluating the same people within each comparison shows why a study choosing an extra test should measure both the accuracy of the probabilities and the consequences for its invitation list.

## Supporting information

Supplement 1 Methods and results

Supplement 2 Sensitivity analyses

Supplement 3 Analysis plan

Supplement 4 Reporting checklist

Analysis code and aggregate data

## Data Availability

Individual A4 data are available via ACTC A4/LEARN (https://www.a4studydata.org/) under a data use agreement. The code archive is supplied as a supplementary file and excludes participant records, scans, weights, individual predictions and keys.

## Abbreviations

A4: Anti-Amyloid Treatment in Asymptomatic Alzheimer’s Disease
CDR: Clinical Dementia Rating
CFI: Cognitive Function Index
CNN: convolutional neural network
IBS: integrated Brier score
IPA: index of prediction accuracy
IPCW: inverse probability of censoring weighting
MMSE: Mini-Mental State Examination
MRI: magnetic resonance imaging
PACC: Preclinical Alzheimer’s Cognitive Composite
PET: positron emission tomography
SUVR: standardized uptake value ratio

## Declarations

### Ethics approval and consent to participate

The Research Ethics Committees of Tarbiat Modares University approved this secondary analysis on 2 June 2025 (IR.MODARES.REC.1404.039). The parent A4 trial received institutional ethics approval and obtained written informed consent from participants. We used de-identified data and had no contact with participants.

### Consent for publication

No identifiable participant information is included.

### Funding

This secondary analysis received no specific grant. Neither the authors nor their institutions received any payments or services from a third party at any time for any aspect of this secondary analysis. The funding and in-kind support for the parent A4 trial and the companion LEARN study are described in the acknowledgements.

### Competing interests

The authors declare no competing financial or non-financial interests. In the past 36 months, neither the authors nor their institutions received payments or services from a third party that could be perceived to influence this work.

### Authors’ contributions

Alireza Sedghi: Conceptualization, Investigation, Formal analysis, Writing – original draft, Writing – review and editing. Hojjatollah Farahani: Conceptualization, Investigation, Formal analysis, Supervision, Writing – review and editing. Zahra Bahmani Dehkordi: Conceptualization, Investigation, Writing – review and editing; methodological troubleshooting.

### Data and code availability

Individual A4 data are available to approved researchers through the Alzheimer’s Clinical Trials Consortium A4/LEARN resource (https://www.a4studydata.org/) [25]. Access is subject to the study’s data-use agreement. The accompanying code archive contains analysis scripts, aggregate results and instructions for rebuilding the comparisons. The archive excludes participant records, scans, model weights, individual predictions and private linkage keys. Repeating image training requires authorized access to the documented release and derived inputs.

### Registration and analysis plan

The A4 trial is registered at ClinicalTrials.gov (NCT02008357, https://clinicaltrials.gov/study/NCT02008357). This post hoc prognostic analysis involved no new intervention or participant recruitment. It was not prospectively registered. Supplement 3 describes the dated analysis plan and amendment.

## Acknowledgements

The A4 Study was a secondary prevention trial in preclinical Alzheimer’s disease, aiming to slow cognitive decline associated with brain amyloid accumulation in clinically normal older individuals.

The A4 Study was funded by a public-private-philanthropic partnership, including funding from the National Institutes of Health-National Institute on Aging, Eli Lilly and Company, Alzheimer’s Association, Accelerating Medicines Partnership, GHR Foundation, an anonymous foundation, and additional private donors, with in-kind support from Avid Radiopharmaceuticals, Cogstate, Albert Einstein College of Medicine and the Foundation for Neurologic Diseases. The companion observational Longitudinal Evaluation of Amyloid Risk and Neurodegeneration (LEARN) Study was funded by the Alzheimer’s Association and GHR Foundation.

The A4 and LEARN Studies were led by Dr. Reisa Sperling at Brigham and Women’s Hospital, Harvard Medical School, and Dr. Paul Aisen at the Alzheimer’s Therapeutic Research Institute (ATRI) at the University of Southern California. The A4 and LEARN Studies were coordinated by ATRI at the University of Southern California, and the data are made available under the auspices of Alzheimer’s Clinical Trial Consortium through the Global Research & Imaging Platform (GRIP).

The complete A4/LEARN study team list is available from the Alzheimer’s Clinical Trials Consortium [26].

We would like to acknowledge the dedication of the study participants and their study partners who made the A4 and LEARN Studies possible.

## Notes

### Competing Interest Statement

The authors have declared no competing interest.

### Author Declarations

The Research Ethics Committees of Tarbiat Modares University gave ethical approval for this work on 2 June 2025 (IR.MODARES.REC.1404.039). The parent A4 trial had institutional ethics approval and written informed consent. This secondary analysis used de-identified data, with no participant contact and no identifiable participant information. The parent A4 trial is registered at ClinicalTrials.gov as NCT02008357; this post hoc secondary analysis was not prospectively registered and involved no new intervention or recruitment.

