## Supplement 1 Methods and results for "MRI and entorhinal tau PET for three-year risk prediction in preclinical Alzheimer’s disease"

### Supplement 1. Methods and complete numerical results

The nine comparisons in Table 2 use the same adjustment within each performance metric. Here we also give nominal intervals and intervals adjusted over both metrics (18 comparisons). The analyses are post hoc and internally evaluated. Supplement 2 reports the earlier sensitivity analyses with their own comparison families.

#### S1. Populations, timing and missingness

| Population | n | Events by year 3 | Censored before year 3 | At risk at year 3 |
| --- | --- | --- | --- | --- |
| MRI cohort | 1059 | 104 | 146 | 809 |
| Regional panel | 1053 | 102 | 146 | 805 |
| Tau PET | 358 | 47 | 38 | 273 |
| Plasma | 696 | 69 | 99 | 528 |
| Amyloid images | 544 | 50 | 89 | 405 |

For participants censored before year three, event status at that horizon was unknown. We recorded 239 events over full follow-up, including 104 by three years. The trial report and registry describe recruitment. We did not independently reconstruct the distribution of retained participants by site or calendar period. Table 1 gives baseline measurements. Supplement 2 details selection and missingness. The A4 agreement governs the imaging data. Exclusion of an array does not establish that the original scan cannot be recovered.

##### Table S1. Subset versus complement standardized differences

| Variable | Amyloid image | Plasma | Tau |
| --- | --- | --- | --- |
| Age | −0.13 | 0.11 | 0.09 |
| Education | −0.16 | 0.19 | −0.23 |
| PACC | 0.14 | 0.28 | −0.15 |
| MMSE | 0.11 | 0.17 | −0.18 |
| Centiloid | −0.02 | 0.28 | −0.12 |
| Men | −0.48 | 0.02 | 0.08 |
| APOE ε4 | −0.03 | 0.12 | −0.05 |
| Treatment | −0.03 | −0.02 | 0.01 |

A positive difference means that the group with the measurement had a higher mean or proportion than the rest of the MRI cohort. We divided each mean difference by the square root of the average of the two sample variances. We used the corresponding pooled Bernoulli variance for binary variables. The comparison groups without the measurement comprised 515 people for amyloid images, 363 for plasma and 701 for tau. The differences describe selection and cannot identify its cause or establish that data were missing at random.

All 358 participants with tau PET had a Cognitive Function Index (CFI) score. They completed the screening form 41–181 days before randomization (median 86 days). Every entorhinal scan fell within the 183-day window on or before randomization. We checked dates and participant identifiers privately and do not distribute them.

### S2. Imaging architecture, fitting and analysis definitions

| Component | Recorded setting |
| --- | --- |
| Input | Single-channel 128×128×128; MRI standardization within template mask; PET source intensity retained, quantitative scale unverified |
| MRI preprocessing | N4, shrink factor 4; nonlinear ANTs iterations 40/20/0; MNI152NLin2009cAsym; 1.5-mm analysis spacing |
| MRI QC | Finite geometry/intensity; template correlation ≥0.40; coverage ≥0.75; positive-Jacobian fraction ≥0.99 |
| Architecture | Local amuse_x_hybrid3d: 297,181 parameters; residual channels 16/32/64/96; instance normalization and GELU; four spatial scales pooled to $8^3$, projected to 96 channels and softmax-combined; global pooling; 128-dimensional representation |
| Network output | Nine sigmoid conditional-hazard outputs; likelihood for observed events and censoring; not a standard ResNet18 or pretrained encoder |
| Interval boundaries, days | 0, 182.5, 365, 547.875, 730.5, 913.125, 1095.75, 1278.375, 1461, 1640 |
| Optimizer and selection | AdamW; weight decay 0.001; learning rate 0.0001 or 0.0003 selected inside expert pool; 12–60 epochs; early-stopping patience 10; batch size 4 |
| Augmentation | MRI small shifts up to 2 voxels and Gaussian noise SD 0.01 during fitting; no test-time augmentation |
| Partitions | 5 outer folds; seed 20261003; event/treatment strata; 3 disjoint component partitions; expert selection 80:20, then refit; seeds 13/29/47 |
| Fusion | Negative-log-survival at days 547.875/821.71875/1095.75; imputer/scaler fit only on head rows; ridge Cox $\alpha=10$, Breslow ties; average final curves over 9 expert–head pairs |
| Tabular additions | 3 inner folds; ridge $\alpha=0.1/1/10$; minimum IBS and one-standard-error preference for larger $\alpha$; complete outer-training sample |
| Runtime | Python 3.11; PyTorch 2.5.1+cu121; scikit-learn 1.8; scikit-survival 0.27; statsmodels 0.14.6; NVIDIA RTX 4060 Laptop 8 GB |
| Numerical policy | Primary image experts used AMP; TF32 disabled; separate FP32 feature/head sensitivity is not the identical AMP model |
| Interpretation | Full-follow-up training through 1,640 days; main performance at 3 years; automated QC is not a claim of complete independent anatomical review |

The parameter count and software versions describe the implementation used in these analyses. The archive provides the architecture and configuration files. It contains neither model weights nor identifiable scans.

The 23 native-space features are bilateral sums divided by intracranial volume: Amygdala, Caudate, Cerebellar Gray Matter, Cerebellar White Matter, Cortical Gray Matter, Entorhinal, Fusiform, Hippocampus, Inferior Lateral Ventricle, Inferiorparietal, Inferiortemporal, Lateral Ventricle, Middletemporal, Pallidum, Parahippocampal, Putamen, Superiorfrontal, Superiorparietal, Superiortemporal, Temporalpole, Thalamus, Ventral Diencephalon, WMHypo. These were source NeuroQuant regions or compartments, not an atlas invented for this comparison. Exact scan-day linkage, positive intracranial volume and finite complete ratios left 1,053 participants; the reference was refitted on the same rows.

Network survival at an interval boundary equals the product of (1 − conditional hazard) through that boundary. Linear interpolation on the fixed evaluation grid supplies survival at the three feature horizons; features are −log(clipped survival). The scikit-survival Cox objective is negative partial log likelihood/n + $\alpha||\beta||^2/(2n)$, so the fixed $\alpha$ policy is not a fixed effective-degrees-of-freedom policy across different head samples. Supplement 2 Table S11 reports actual head complexity and nested tuning.

At time t, the Brier numerator sums event-by-t survival-probability squared errors divided by training censoring survival at the event, plus event-free-beyond-t squared risk divided by training censoring survival at t; earlier-censored records contribute zero. Division is by the full held-out n. Trapezoidal integration over nine fixed points from day 365 to 1095.75 and division by that interval give IBS. IPA = 1 − IBS/IBS_null uses the matched training-derived Kaplan–Meier null. ΔIPA points = 100×(IBS_reference−IBS_augmented)/IBS_null. Uno C uses within-fold weighted comparable pairs; fold values are weighted by sample size, not replaced by cross-fold pairs.

### S3. All performance estimates and comparison families

| Contrast | IBS ref / aug | Uno C ref / aug | 3-y AUC ref / aug | Usable C draws |
| --- | --- | --- | --- | --- |
| C → C+A | 0.04069 / 0.04030 | 0.669 / 0.686 | 0.681 / 0.694 | 20000/20000 |
| C+A → C+A+M | 0.04030 / 0.04040 | 0.686 / 0.685 | 0.694 / 0.694 | 20000/20000 |
| C+A → C+A+V | 0.03991 / 0.03979 | 0.682 / 0.698 | 0.691 / 0.710 | 20000/20000 |
| C+A+M → C+A+M+P | 0.04064 / 0.04059 | 0.719 / 0.706 | 0.722 / 0.709 | 19998/20000 |
| C+A → C+A+B | 0.04053 / 0.04015 | 0.698 / 0.707 | 0.712 / 0.720 | 20000/20000 |
| C+A → C+A+T (Cox) | 0.04956 / 0.04680 | 0.704 / 0.777 | 0.717 / 0.794 | 19670/20000 |
| C+A → C+A+T (forest) | 0.05113 / 0.04972 | 0.655 / 0.710 | 0.669 / 0.728 | 19670/20000 |
| C+A+M → C+A+M+T | 0.05024 / 0.04726 | 0.688 / 0.770 | 0.699 / 0.786 | 19670/20000 |
| S+A → S+A+T | 0.04963 / 0.04651 | 0.714 / 0.775 | 0.730 / 0.795 | 19670/20000 |

We retained the original estimates of area under the curve (AUC) without using them for further model selection or testing. All 20,000 draws yielded IBS and IPA values. For tau, 330 draws lacked comparable pairs in at least one fold. We excluded each such draw from the five-fold concordance estimate. Supplement 2 presents alternative statistics that use all draws.

#### ΔIPA, percentage points

| Contrast | Estimate | Nominal 95% | 9-comparison | 18-comparison |
| --- | --- | --- | --- | --- |
| C → C+A | 0.91 | −1.69 to 3.39 | −2.79 to 4.27 | −3.21 to 4.56 |
| C+A → C+A+M | −0.24 | −0.74 to 0.23 | −0.95 to 0.42 | −1.01 to 0.48 |
| C+A → C+A+V | 0.29 | −3.13 to 3.63 | −4.63 to 5.12 | −4.99 to 5.45 |
| C+A+M → C+A+M+P | 0.10 | −1.08 to 1.25 | −1.60 to 1.80 | −1.71 to 1.97 |
| C+A → C+A+B | 0.88 | −1.70 to 3.55 | −2.83 to 4.60 | −3.07 to 4.96 |
| C+A → C+A+T (Cox) | 5.17 | −0.47 to 10.40 | −3.50 to 12.61 | −4.53 to 13.42 |
| C+A → C+A+T (forest) | 2.65 | −1.55 to 6.79 | −3.41 to 8.45 | −3.89 to 8.84 |
| C+A+M → C+A+M+T | 5.57 | 1.14 to 9.93 | −0.79 to 11.86 | −1.63 to 12.35 |
| S+A → S+A+T | 5.83 | 0.75 to 10.77 | −1.78 to 12.95 | −2.56 to 13.62 |

#### ΔUno concordance

| Contrast | Estimate | Nominal 95% | 9-comparison | 18-comparison |
| --- | --- | --- | --- | --- |
| C → C+A | 0.017 | −0.016 to 0.050 | −0.030 to 0.064 | −0.033 to 0.068 |
| C+A → C+A+M | −0.000 | −0.007 to 0.007 | −0.010 to 0.010 | −0.011 to 0.011 |
| C+A → C+A+V | 0.015 | −0.023 to 0.053 | −0.038 to 0.070 | −0.041 to 0.075 |
| C+A+M → C+A+M+P | −0.013 | −0.029 to 0.002 | −0.037 to 0.009 | −0.039 to 0.010 |
| C+A → C+A+B | 0.010 | −0.014 to 0.034 | −0.023 to 0.045 | −0.025 to 0.048 |
| C+A → C+A+T (Cox) | 0.073 | 0.031 to 0.120 | 0.015 to 0.144 | 0.009 to 0.150 |

| Contrast | Estimate | Nominal 95% | 9-comparison | 18-comparison |
| --- | --- | --- | --- | --- |
| C+A → C+A+T (forest) | 0.055 | −0.011 to 0.128 | −0.038 to 0.161 | −0.045 to 0.169 |
| C+A+M → C+A+M+T | 0.082 | 0.039 to 0.130 | 0.021 to 0.152 | 0.017 to 0.161 |
| S+A → S+A+T | 0.061 | 0.017 to 0.110 | 0.002 to 0.136 | −0.003 to 0.144 |

#### ΔIBS, augmented minus reference

| Contrast | Estimate | Nominal 95% | 9-comparison | 18-comparison |
| --- | --- | --- | --- | --- |
| C → C+A | −0.000388 | −0.001480 to 0.000696 | −0.001901 to 0.001157 | −0.002063 to 0.001266 |
| C+A → C+A+M | 0.000103 | −0.000100 to 0.000313 | −0.000187 to 0.000400 | −0.000209 to 0.000422 |
| C+A → C+A+V | −0.000122 | −0.001575 to 0.001275 | −0.002201 to 0.001836 | −0.002338 to 0.001944 |
| C+A+M → C+A+M+P | −0.000045 | −0.000542 to 0.000439 | −0.000763 to 0.000630 | −0.000829 to 0.000682 |
| C+A → C+A+B | −0.000373 | −0.001533 to 0.000700 | −0.002060 to 0.001124 | −0.002155 to 0.001214 |
| C+A → C+A+T (Cox) | −0.002765 | −0.005840 to 0.000235 | −0.007020 to 0.001796 | −0.007362 to 0.002161 |
| C+A → C+A+T (forest) | −0.001418 | −0.003776 to 0.000775 | −0.004744 to 0.001675 | −0.004963 to 0.001951 |
| C+A+M → C+A+M+T | −0.002979 | −0.005576 to −0.000579 | −0.006651 to 0.000379 | −0.006969 to 0.000741 |
| S+A → S+A+T | −0.003121 | −0.006034 to −0.000379 | −0.007158 to 0.000882 | −0.007530 to 0.001347 |

The 18-comparison adjustment covers changes in IPA and Uno concordance. The change in IBS expresses probability error on its original scale. These percentile intervals condition on the fitted models and do not account for every earlier analysis choice or repetition of model development. Monte Carlo error is greater in the tails. A rounded lower bound near zero warrants care. We did not specify a clinical equivalence margin in advance.

### S4. Calibration of both models in each pair

| Pair / model | Joint intercept (95%) | Slope (95%) | CITL (95%) | O/E (95%) |
| --- | --- | --- | --- | --- |
| C → C+A; reference | 0.41 (−0.37 to 1.20) | 1.21 (0.84 to 1.61) | 0.00 (−0.21 to 0.20) | 1.00 (0.84 to 1.18) |
| C → C+A; augmented | −0.02 (−0.64 to 0.62) | 0.99 (0.70 to 1.31) | −0.00 (−0.22 to 0.19) | 1.00 (0.84 to 1.17) |
| C+A → C+A+M; reference | −0.02 (−0.64 to 0.62) | 0.99 (0.70 to 1.31) | −0.00 (−0.22 to 0.19) | 1.00 (0.84 to 1.17) |
| C+A → C+A+M; augmented | −0.08 (−0.70 to 0.55) | 0.96 (0.68 to 1.28) | −0.00 (−0.22 to 0.19) | 1.00 (0.83 to 1.17) |
| C+A → C+A+V; reference | −0.09 (−0.71 to 0.55) | 0.95 (0.66 to 1.28) | 0.01 (−0.21 to 0.22) | 1.01 (0.84 to 1.20) |
| C+A → C+A+V; augmented | −0.39 (−0.91 to 0.12) | 0.79 (0.56 to 1.04) | 0.01 (−0.22 to 0.22) | 1.01 (0.84 to 1.20) |
| C+A+M → C+A+M+P; reference | −0.08 (−0.93 to 0.81) | 0.98 (0.61 to 1.41) | −0.04 (−0.39 to 0.24) | 0.97 (0.72 to 1.21) |
| C+A+M → C+A+M+P; augmented | −0.18 (−1.02 to 0.63) | 0.93 (0.58 to 1.34) | −0.05 (−0.41 to 0.22) | 0.96 (0.71 to 1.20) |

| Pair / model | Joint intercept (95%) | Slope (95%) | CITL (95%) | O/E (95%) |
| --- | --- | --- | --- | --- |
| C+A → C+A+B; reference | −0.11 (−0.82 to 0.71) | 0.95 (0.63 to 1.33) | −0.00 (−0.28 to 0.26) | 1.00 (0.79 to 1.23) |
| C+A → C+A+B; augmented | −0.24 (−0.85 to 0.40) | 0.88 (0.60 to 1.20) | −0.01 (−0.30 to 0.25) | 0.99 (0.78 to 1.22) |
| C+A → C+A+T (Cox); reference | 0.12 (−0.74 to 1.03) | 1.08 (0.63 to 1.63) | −0.01 (−0.35 to 0.28) | 0.99 (0.75 to 1.24) |
| C+A → C+A+T (Cox); augmented | 0.16 (−0.65 to 1.04) | 1.13 (0.71 to 1.66) | −0.03 (−0.37 to 0.25) | 0.97 (0.75 to 1.21) |
| C+A → C+A+T (forest); reference | −0.05 (−1.08 to 1.08) | 0.96 (0.43 to 1.60) | 0.02 (−0.32 to 0.31) | 1.01 (0.77 to 1.28) |
| C+A → C+A+T (forest); augmented | −0.17 (−1.00 to 0.68) | 0.90 (0.47 to 1.44) | −0.01 (−0.36 to 0.27) | 0.99 (0.75 to 1.23) |
| C+A+M → C+A+M+T; reference | 0.40 (−0.63 to 1.51) | 1.22 (0.67 to 1.85) | 0.03 (−0.30 to 0.32) | 1.02 (0.77 to 1.29) |
| C+A+M → C+A+M+T; augmented | 0.56 (−0.36 to 1.56) | 1.35 (0.85 to 1.95) | −0.00 (−0.34 to 0.28) | 1.00 (0.76 to 1.24) |
| S+A → S+A+T; reference | 0.16 (−0.74 to 1.21) | 1.10 (0.63 to 1.73) | −0.00 (−0.34 to 0.29) | 1.00 (0.76 to 1.25) |
| S+A → S+A+T; augmented | 0.22 (−0.62 to 1.19) | 1.15 (0.70 to 1.74) | −0.02 (−0.36 to 0.27) | 0.99 (0.75 to 1.22) |

We pooled the held-out predictions using the censoring weights from each outer training set. We estimated the intercept and slope jointly. For calibration-in-the-large (CITL), we fixed the slope at one. O/E compares weighted observed and expected event counts. Each interval uses 2,000 within-fold resamples of the original predictions. We did not recalibrate the models. The file calibration_folds.csv and the calibration JSON files give the fold estimates. Figure 3 shows four matched comparisons. Intervals that include the ideal value cannot establish equivalence.

### S5. Decision thresholds, invitation capacity and trial illustration

| Risk threshold | All | None | Reference | With tau | Δ /100 (6-threshold CI) |
| --- | --- | --- | --- | --- | --- |
| 5% | 9.51 | 0.00 | 9.86 | 9.82 | −0.05 (−1.08 to 0.47) |
| 10% | 4.49 | 0.00 | 6.18 | 6.76 | 0.58 (−1.35 to 2.42) |
| 15% | −1.13 | 0.00 | 3.50 | 4.95 | 1.45 (−0.38 to 3.52) |
| 20% | −7.46 | 0.00 | 2.88 | 4.07 | 1.19 (−1.25 to 3.90) |
| 25% | −14.62 | 0.00 | 2.46 | 3.97 | 1.50 (−1.42 to 4.60) |
| 30% | −22.81 | 0.00 | 0.58 | 3.15 | 2.57 (−0.37 to 5.82) |

Decision net benefit is $n^{-1} \Sigma wI(\text{invited})[Y-(1-Y)p/(1-p)]$, multiplied by 100. $Y=1$ denotes a confirmed event by three years. Weights are inverse training censoring survival at the event or at the horizon for known survivors; earlier-censored subjects receive zero weight. These invitation thresholds were post-hoc scenarios, not clinical cutoffs selected for demonstrated benefit. All nine contrasts and six thresholds are retained in thresholds.csv. Acquisition, radiation, disclosure and follow-up costs are not estimated from these data.

| Population / capacity | Invited, n | Events without / with tau | KM risk ref / tau, % | Δ points (reranked 95%) |
| --- | --- | --- | --- | --- |
| All arms / Half | 180 | 33 / 38 | 19.4 / 22.4 | +2.94 (−0.13 to +5.89) |

| Population / capacity | Invited, n | Events without / with tau | KM risk ref / tau, % | Δ points (reranked 95%) |
| --- | --- | --- | --- | --- |
| All arms / Third | 122 | 29 / 31 | 24.8 / 26.7 | +1.93 (−1.16 to +8.43) |
| All arms / Quarter | 92 | 24 / 27 | 27.0 / 31.0 | +4.04 (−0.84 to +11.31) |
| Placebo / Half | 91 | 19 / 19 | 22.7 / 22.4 | −0.32 (−3.07 to +4.67) |
| Placebo / Third | 62 | 14 / 16 | 25.0 / 28.0 | +3.03 (−3.25 to +11.54) |
| Placebo / Quarter | 47 | 11 / 15 | 24.4 / 34.8 | +10.33 (−1.19 to +17.36) |

Both rules invited the same number in each fold. We rounded each capacity up to the nearest whole person. The file invitation_scenarios.csv identifies the population and capacity. At half capacity, 154 of the 180 names were common to both lists. All 33 events on the reference list occurred in this shared group. The 26 reference-only invitees had no events, and the 26 invited only with tau had five. These counts describe the overlap. For inference we reranked candidates in every sample and treated the fixed-membership analysis as secondary.

| Population / capacity | Fixed-membership 95% | Reranked 95% | Six-scenario reranked 95% |
| --- | --- | --- | --- |
| Trial mix / half | 0.52 to 5.77 | −0.13 to 5.89 | −1.09 to 7.26 |
| Trial mix / third | −2.48 to 6.46 | −1.16 to 8.43 | −2.95 to 9.99 |
| Trial mix / quarter | −1.79 to 10.12 | −0.84 to 11.31 | −2.79 to 13.32 |
| Placebo / half | −4.08 to 3.45 | −3.07 to 4.67 | −4.69 to 6.80 |
| Placebo / third | −3.42 to 10.07 | −3.25 to 11.54 | −5.80 to 14.61 |
| Placebo / quarter | 2.01 to 19.85 | −1.19 to 17.36 | −3.60 to 21.22 |

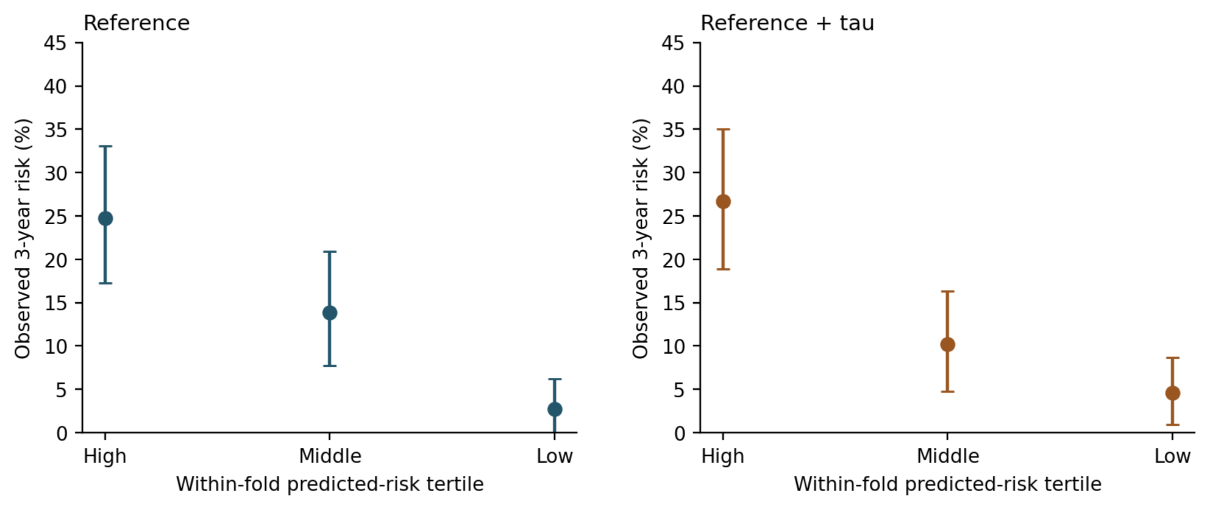



Figure S1. Three-year Kaplan–Meier risk by predicted-risk group. Points show observed risks and lines show nominal 95% intervals. We divided participants into thirds within each fold. Groups were the same size for each rule but could contain different people.

Trial-size illustration: $\text{ceil}[4(z0.975+z0.80)^2/\log(0.70)^2] = 247$ events. For observed placebo risk $p0$, assumed treatment risk $p1 = 1-(1-p0)\^{}0.70$. The projected even randomized n is $2\times\text{ceil}[247/(p0+p1)]$. This is a hypothetical proportional-hazards calculation, not an estimated solanezumab effect. Accrual, future dropout, competing risks, treatment heterogeneity and acquisition costs are omitted.

| Placebo capacity | n / events ref:tau | Projected randomized n, ref / tau | Eligible screened, ref / tau |
| --- | --- | --- | --- |
| All | 182 / 22:22 | 2166 / 2166 | 2166 / 2166 |

| Placebo capacity | n / events ref:tau | Projected randomized n, ref / tau | Eligible screened, ref / tau |
| --- | --- | --- | --- |
| Half | 91 / 19:19 | 1260 / 1278 | 2520 / 2556 |
| Third | 62 / 14:16 | 1144 / 1018 | 3359 / 2989 |
| Quarter | 47 / 11:15 | 1170 / 816 | 4531 / 3160 |

### S6. Analysis scope and sources

The study used the A4 trial cohort. Site and calendar distributions and the NeuroQuant version were unavailable. We did not perform a full site-held-out or external evaluation, a prospective test-selection trial or a clinical deployment study. The attribution checks did not validate a saliency map. The discussion addresses region selection and uncertainty from model development. The checklist identifies the corresponding manuscript sections.

The article cites the methods for weighting, concordance, prediction accuracy, calibration, survival networks and decision curves. Supplement 2 cites the original sample-size paper and its correction. The software archive includes aggregate results, figures, configuration files and reconstruction instructions. Participant images, individual predictions and model weights remain restricted.
