## Supplement 2 Sensitivity analyses for "MRI and entorhinal tau PET for three-year risk prediction in preclinical Alzheimer’s disease"

### Supplement 2. Supporting sensitivity analyses

These sensitivity analyses use the same study cohort as the main article. Tables S1–S12, resampling seeds and comparison families in this supplement refer to the individual analyses below. For the nine main comparisons use Table 2 of the article and Supplement 1, which report the common adjustment based on 20,000 paired draws. Earlier analyses with 40,000 draws answer the sensitivity questions specified here. They are not independent replications.

Tables 1 and 2 in the article describe the participants and the main comparisons. Figure 3 and Supplement 1 show calibration. The article cites the shared statistical methods. The two references at the end of this supplement document the corrected sample-size calculation.

#### S1. Cohort construction, predictor definitions and completeness

Of 1,169 A4 source participants, 63 lacked qualifying CDR follow-up after the upstream PET/CDR index. Subsequent exclusions were missing eligible MRI/florbetapir linkage (20), absence of a qualifying CDR-zero assessment (3), no post-landmark follow-up (1), and predictors outside the permitted window (2). Automated image checks then excluded 21, leaving 1,059 participants and 239 events. PET-image, plasma and tau subsets contained 544, 696 and 358 participants; these subsets overlap. Only 109 participants with 24 events had all four modalities, so a joint four-modality model was not fitted. The upstream membership reconstruction exactly reproduced the saved 1,106 A4 participants. In the final 1,059-person cohort, the landmark minus randomization offset was zero for all participants.

The first analyzed baseline florbetapir scan was matched to the nearest eligible MRI within 183 days. An initial anchor used the latest of the MRI, amyloid PET and randomization dates. The nearest CDR assessment was selected by date before requiring CDR=0 and a gap no greater than 183 days; the final landmark was the later of the anchor and CDR dates. Earlier positive CDR was disallowed. MRI/PET and eligible cognition/plasma had to be within the pre-landmark 183-day window, and participants needed subsequent CDR follow-up. This algorithm yielded randomization as the landmark in all included records; it was not replaced retrospectively by a different eligibility rule.

All seven clinical predictors and quantitative amyloid were complete in the final analysis frame, while each hippocampal, entorhinal and ventricular volume ratio had six missing entries. Landmark-eligible PET images, plasma p-tau217 and tau PET were unavailable for 515, 363 and 701 participants, respectively, and these missing modalities remained excluded. These counts describe eligibility for analysis rather than completeness of the raw source data. Median imputation and standardization were learned within the relevant training partitions; source-extraction accrual dates and full center-specific/training-pool distributions remain unreported. Among the 515 participants without eligible PET images, 227 were absent from the assembled input list (93 men, 134 women) and 288 had nonfinite source arrays (176 men, 112 women). The remaining 544 passed that check and exactly matched final PET membership. This local accounting leaves repository availability and the cause of the sex-related imbalance unresolved. Nonfinite values were detected before local resampling, which used zero outside the grid. Establishing whether they were intracranial would require a usable mask in PET source space; the archived exclusion reason alone leaves their location and origin undetermined.

APOE ε4 was encoded as carrier versus noncarrier, and Lilly plasma p-tau217 was log-transformed. The tau measure was bilateral mean entorhinal flortaucipir SUVR referenced to cerebellar crus: 340 measurements preceded the landmark and 18 coincided with it (median lead, 12 days; maximum,

77). Prediction used volume/ICV ratios, whereas association models used standardized log volume with separate log ICV adjustment. PET inputs represented spatial patterns with an unverified intensity scale, with quantitative SUVR and Centiloid values retained as distinct measurements. Plasma summaries in Table 1 retain U/mL, while prediction used the logarithm. Biomarker summaries use available observations, cell-specific denominators and no descriptive imputation.

#### S2. Final image and fusion-model specification

MRI preprocessing used N4 (shrink factor four) and ANTs nonlinear registration (40/20/0 iteration schedule) to MNI152NLin2009cAsym at $128^3$ voxels and 1.5-mm spacing. Brain-mask intensities were clipped at the 0.5th and 99.5th percentiles, standardized, and set to zero outside the mask. Automated thresholds included template correlation ≥0.40, coverage ≥0.75 and positive-Jacobian fraction ≥0.99, with geometry and finite-value checks. Complete visual review was unavailable; automated success does not certify registration validity. The PET cache used affine-aware grid resampling without additional per-scan z scoring or tracer-reference calibration. Its source intensity scale was not validated as equivalent to regional SUVR or Centiloid; quantitative equivalence is therefore not claimed.

Separate MRI and PET networks used channel widths 16/32/64/96, residual blocks, instance normalization and GELU. Four spatial scales were pooled to $8^3$, projected to 96 channels and combined by learned softmax weights, followed by global pooling and a 128-dimensional representation. Nine conditional hazards used boundaries 0, 182.5, 365, 547.875, 730.5, 913.125, 1095.75, 1278.375, 1461 and 1640 days. The discrete-time likelihood included the event interval for events and only fully observed intervals for censoring. Boundary events belong to the interval ending there; censoring at a boundary denotes completed survival of that interval.

Five outer folds were stratified by event and treatment (split seed 20261003). Each outer training set supplied three component splits, approximately two thirds for the image expert and one third for fusion. The expert pool was split 80:20 for fitting/stopping, then refitted on the full expert pool for the selected duration. Seeds 13, 29 and 47 crossed with three components yielded nine curves per test participant and 45 fusion fits overall. AdamW used weight decay 0.001 and learning-rate candidates 0.0001/0.0003 (smaller preferred for a tie), 12–60 epochs, patience 10 and batch size four. MRI augmentation used shifts of at most two voxels with zero-filled edges and noise SD 0.01; there was no test-time augmentation. Training used mixed precision with TF32 disabled. The 45 refitted MRI experts each included 564–566 participants and 127–128 events over full follow-up (49–63 by three years). Learning used the full discrete-time follow-up; the three-year evaluation count alone is not the training event count.

The ridge-Cox fusion head (penalty 10; Breslow ties) received negative log survival at 547.875, 821.71875 and 1095.75 days per modality, with tabular predictors. Reference and augmented heads used matched training rows. Stronger clinical Cox benchmarks used all outer-training rows and three inner folds, ridge candidates 0.1/1/10, and a one-standard-error rule favoring stronger regularization. Forests used 150 trees, maximum depth eight, square-root feature sampling and leaf-size candidates 5/10/20 (larger preferred under the same rule). Tau heads used only eligible rows with fixed image checkpoints; their 79–109 participants and 18–29 events per fit are more informative than the nominal subset size alone.

### S3. Evaluation and supporting analyses

IBS used nine equally spaced times from 365 to 1095.75 days, distinct from both hazard boundaries and feature horizons, with supported follow-up and training-derived censoring weights. Paired within-fold bootstraps retained fitted models and censoring distributions. Bonferroni limits used the $0.05/(2K)$ and $1-0.05/(2K)$ quantiles of valid differences, with $K=8/7/3/2$ for MRI-blood/PET/tau/stronger-comparator families separately by metric. Tau used 40,000 paired draws, yielding 40,000 estimable IBS and 39,361 estimable concordance draws. Zero comparable-pair support occurred in at least one fold for each undefined draw (636 in fold 2; three in fold 5), omitting that entire weighted-mean concordance draw. Fold 2 contained 70 people and four three-year events, with an approximately 1.63% probability of resampling none of those events in 70 replacement draws; the observed instability therefore reflects sparse event support. Every IBS draw remained estimable. Wider tau checks used $K=20$ per metric and $K=40$ jointly, with unenumerated historical model/region choices outside their scope. Pooled cross-fold concordance and event-stratified resampling would change the estimand or conditioning and were retained as distinct concepts. Tables S1 and S2 give main MRI/plasma and PET contrasts and full-training comparators. Absolute C intervals in Table 2 used 2,000 resamples, all estimable, checked against the library on original folds and duplicated-record resamples. These nominal intervals and IPA intervals quantify model precision separately from paired improvements. Original epoch histories are in Supplementary Code without participant membership.

We evaluated three-year calibration within folds and in pooled held-out predictions, retaining each fold's training-derived weights. Events used censoring survival immediately before the event, horizon controls used its value at the horizon, and earlier-censored records received zero weight. Joint intercept/slope, fixed-slope calibration-in-the-large and the IPCW observed/expected ratio described the existing predictions without recalibrating them against test outcomes. Conditional intervals used 2,000 paired within-fold resamples; the ratio compared weighted observed and predicted events in the same records. Figure 3 groups eligible predictions into three ordered bins, with weighted predicted/observed means and bootstrap intervals for observed fractions. A full risk histogram includes participants censored early, while the weighted logistic curve and 2,000-resample pointwise 95% bands cover the central 95% of risks with observed horizon status. This curve displays the joint logistic fit, separately from flexible nonparametric smoothing or recalibration.

PACC mixed models included participant-specific intercepts and slopes with unstructured covariance, maximum likelihood, clinical main effects and their time interactions. Random-effect time was centered at 2.25 years. After risk was standardized across unique participants, its interaction with time estimated annual PACC change per SD. A sensitivity refitted 45 prediction heads without PACC/MMSE, retaining fixed image networks and baseline-cognition adjustment in the longitudinal model. Regional log-volume Cox models were manufacturer-stratified with participant-robust uncertainty; Table S3 gives both association outcomes and their distinct scales. Matched mixed models separately used C+A and C+A+M risk, while the fold sensitivity standardized risk within each outer fold and added fold and fold-by-time terms. These analyses compare association patterns, leaving independent imaging performance and a formal contrast of correlated coefficients untested.

Table S4 summarizes sensitivities to endpoint, manufacturer and numerical precision. Endpoint alternatives change the target estimand. Manufacturer holdout excluded the held-out manufacturer from expert fitting and selection, using three components and one seed (54 expert fits in the original sensitivity), so its interpretation remains internal. Age, sex and MMSE subgroup summaries were descriptive, with interaction and fairness testing outside their scope. Blood-selection analyses varied assumptions about observed-value selection while leaving unmeasured selection unresolved. Approximate proportional-hazards diagnostics used an unpenalized reference: one fold failed estimation and four p-values ranged from 0.741 to 0.974. Their support for proportional hazards is therefore limited and does not transfer directly to the penalized fusion model.

We applied the three corrected Riley criteria to 7/8/12 parameters, assuming Cox–Snell $R^2$ values of 0.05/0.10/0.15/0.20 [1,2]. We set target shrinkage at 0.90, maximum optimism at 0.05 and the absolute margin for three-year risk at 0.05. These are low-dimensional scenarios, not a justification of neural-network capacity. Seven ancillary deaths occurred after the last qualifying observation (six censored, one after an event), with incomplete disposition fields; an adjudicated competing-risk analysis was not performed.

The separate FP32 sensitivity retained fixed CNNs and refitted small heads; it did not reproduce the primary precision configuration exactly. Ancillary attribution checks involved 10 people, 22 eligible person/pathway units and 66 baselines; 36 baselines passed numerical checks. Degenerate weight-randomization controls and an unperformed label-permutation experiment precluded full attribution validation. Earlier ResNet10/18/34, DenseNet121 and MedNeXt-S comparisons concerned amyloid-status classification; their outcomes are not pooled with this clinical-progression analysis. The aggregate archive distinguishes these scopes. Nested tabular sensitivities and covariate-dependent censoring checks appear in Table S5. All were selected after the original study; the comparison family for the three reduced-predictor tabular contrasts is separate from the original 20 contrasts.

#### Table S1. Participant-matched incremental contrasts in the original predictor sets

##### Matched MRI, blood and PET comparisons

| Set | Reference → augmented | ΔIBS (adjusted interval) | Δconcordance (adjusted interval) | Valid IBS / C resamples |
| --- | --- | --- | --- | --- |
| MRI | C → C + A | −0.000388 (−0.001769 to 0.001092) | 0.0169 (−0.0314 to 0.0615) | 2000 / 2000 |
| MRI | C → C + V | 0.000090 (−0.001049 to 0.001105) | 0.0065 (−0.0347 to 0.0473) | 2000 / 2000 |
| MRI | C + A → C + A + V | 0.000328 (−0.000727 to 0.001322) | 0.0108 (−0.0242 to 0.0436) | 2000 / 2000 |
| MRI | C → C + M | 0.000074 (−0.000187 to 0.000330) | 0.0012 (−0.0106 to 0.0127) | 2000 / 2000 |
| MRI | C + A → C + A + M | 0.000103 (−0.000174 to 0.000393) | −0.0001 (−0.0109 to 0.0106) | 2000 / 2000 |
| MRI | C + A + V → C + A + V + M | 0.000122 (−0.000118 to 0.000345) | −0.0039 (−0.0143 to 0.0057) | 2000 / 2000 |
| Plasma | C + A → C + A + B | −0.000373 (−0.002049 to 0.001168) | 0.0097 (−0.0227 to 0.0478) | 2000 / 2000 |
| Plasma | C + A + B → C + A + M + B | −0.000044 (−0.000601 to 0.000544) | 0.0015 (−0.0126 to 0.0169) | 2000 / 2000 |

| Set | Reference → augmented | ΔIBS (adjusted interval) | Δconcordance (adjusted interval) | Valid IBS / C resamples |
| --- | --- | --- | --- | --- |
| PET | C → C + A | −0.000094 (−0.001956 to 0.001853) | 0.0063 (−0.0533 to 0.0678) | 2000 / 2000 |
| PET | C → C + V | −0.000659 (−0.002912 to 0.001378) | 0.0241 (−0.0380 to 0.0851) | 2000 / 2000 |
| PET | C + A → C + A + V | −0.000152 (−0.002311 to 0.002029) | 0.0369 (−0.0237 to 0.1105) | 2000 / 1999 |
| PET | C → C + M | 0.000129 (−0.000265 to 0.000559) | 0.0080 (−0.0153 to 0.0297) | 2000 / 2000 |
| PET | C + A → C + A + M | 0.000089 (−0.000332 to 0.000584) | 0.0123 (−0.0078 to 0.0358) | 2000 / 1999 |
| PET | C + A + V → C + A + V + M | 0.000327 (−0.000239 to 0.000930) | 0.0044 (−0.0125 to 0.0236) | 2000 / 1999 |
| PET | C + A + M → C + A + M + P | −0.000045 (−0.000714 to 0.000584) | −0.0127 (−0.0359 to 0.0056) | 2000 / 2000 |

Note. Augmented minus reference. Negative ΔIBS and positive Δconcordance favor augmentation. Conditional Bonferroni intervals target 95% family coverage separately for each metric: eight MRI/blood contrasts and seven PET contrasts. C, clinical/cognitive predictors; A, quantitative amyloid; M, MRI features; P, amyloid PET features; V, regional volumes; B, plasma p-tau217. Nominal intervals and all absolute model estimates are retained in Supplementary Code. The main tau contrasts appear in Table 2 of the article.

#### Table S2. MRI increments beyond stronger full-training clinical references

##### Adding MRI to clinical models trained on the full outer training set

| Reference | Augmented | ΔIBS (adjusted interval) | ΔC (adjusted interval) |
| --- | --- | --- | --- |
| Clinical + amyloid: full training | Clinical + amyloid + MRI | 0.000106 (−0.000234 to 0.000437) | 0.0018 (−0.0094 to 0.0144) |
| Clinical + amyloid + volumes: full training | Clinical + amyloid + volumes + MRI | 0.000033 (−0.000348 to 0.000416) | 0.0051 (−0.0066 to 0.0177) |

Note. Bonferroni family size 2, separately per metric; all 2,000 resamples valid. Conditional uncertainty. The clinical-plus-amyloid benchmark had IBS 0.04030, Uno concordance 0.684 and IPA 5.8%; the corresponding MRI-augmented model had IPA 5.6%. Benchmarks and image-fusion models used the same test participants but their specified training pools.

#### Table S3. Longitudinal cognitive associations and regional-volume analyses

##### Associations with subsequent cognition and regional brain volumes

| Analysis or predictor | Sample | Estimate (95% interval) | Scale and adjustment |
| --- | --- | --- | --- |
| PACC: Risk includes cognition | 1049 people / 8557 observations | −0.293 (−0.373 to −0.214) | Annual change per SD risk; nominal 95% interval |
| PACC: Cognition removed from risk head | 1049 people / 8557 observations | −0.216 (−0.285 to −0.147) | Annual change per SD risk; nominal 95% interval |
| CDR: Entorhinal | 1053 people / 237 events | 0.795 (0.662 to 0.955) | HR per SD log volume; Holm $p=0.01427$ |

| Analysis or predictor | Sample | Estimate (95% interval) | Scale and adjustment |
| --- | --- | --- | --- |
| PACC: Entorhinal | 1043 people / 8504 observations | 0.211 (0.139 to 0.282) | Annual change per SD log volume; Holm p=1.434e-08 |
| CDR: Hippocampus | 1053 people / 237 events | 0.720 (0.597 to 0.867) | HR per SD log volume; Holm p=0.001641 |
| PACC: Hippocampus | 1043 people / 8504 observations | 0.313 (0.241 to 0.385) | Annual change per SD log volume; Holm p=3.489e-17 |
| CDR: Lateral ventricle | 1053 people / 237 events | 1.281 (1.087 to 1.509) | HR per SD log volume; Holm p=0.006315 |
| PACC: Lateral ventricle | 1043 people / 8504 observations | −0.125 (−0.191 to −0.059) | Annual change per SD log volume; Holm p=0.0002121 |

Note. Risk-by-time estimates retain baseline cognitive adjustment; the sensitivity refitted 45 risk heads while keeping image networks fixed. Regional CDR models use manufacturer-stratified Cox regression with clinical variables, quantitative amyloid and log intracranial volume adjustment; 986 people contributed informative risk sets. Regional intervals are nominal, with Holm adjustment in separate three-region outcome families. Association and stability diagnostics do not establish incremental prediction, causal anatomy or independent validation.

#### Table S4. Endpoint, manufacturer-holdout and numerical-precision sensitivity analyses

##### Alternative endpoints, scanner manufacturers and numerical precision

| Sensitivity | Participants and events | Estimate |
| --- | --- | --- |
| Confirm at second positive | n=1059; events=239 | IBS 0.04030; concordance 0.684 |
| Censor at last negative | n=1052; events=239 | IBS 0.10749; concordance 0.681 |
| Include terminal positive | n=1059; events=346 | IBS 0.11390; concordance 0.683 |
| Time first confirmed positive | n=1059; events=239 | IBS 0.10667; concordance 0.680 |
| Single positive visit | n=1059; events=426 | IBS 0.15483; concordance 0.666 |
| Hold out GE | n=151; events=34 | ΔIBS −0.000057 (−0.001963 to 0.001649); ΔC 0.0202 (−0.0640 to 0.1153) |
| Hold out PHILIPS | n=55; events=14 | ΔIBS 0.000929 (−0.000726 to 0.002891); ΔC −0.0076 (−0.0753 to 0.0533) |
| Hold out SIEMENS | n=298; events=58 | ΔIBS −0.000293 (−0.001268 to 0.000665); ΔC 0.0226 (−0.0074 to 0.0525) |
| FP32: MRI | 1059/239 participants / events | ΔIBS 0.000019 (−0.000272 to 0.000307) |
| FP32: PET | 544/112 participants / events | ΔIBS −0.000202 (−0.000884 to 0.000381) |

Note. Endpoint rows use the clinical-plus-amyloid Cox model; targets differ and their scores must not be ranked as competing definitions of the same outcome. Manufacturer holdout used a smaller, separately trained ensemble and is internal stress testing. Manufacturer and FP32 difference intervals are conditional and multiplicity-adjusted within their respective families. FP32 used fixed CNN checkpoints, newly generated features and refitted small heads; it is a separate configuration. Full estimates, nominal intervals and other subgroup/selection diagnostics are supplied as aggregate data in Supplementary Code.

#### Table S5. Calibration diagnostics and nested tabular sensitivity analyses

Selected analyses of calibration and precision

| Analysis | Support | Estimate (interval) | Additional result or scope |
| --- | --- | --- | --- |
| Calibration: C+A | n=1059; $\text{events}_{3\gamma}$=104 | Slope 0.99 (0.72 to 1.33) | CITL −0.002 (−0.224 to 0.208); O/E 1.00 (0.83 to 1.19) |
| Calibration: C+A+M | n=1059; $\text{events}_{3\gamma}$=104 | Slope 0.96 (0.69 to 1.28) | CITL −0.004 (−0.227 to 0.206); O/E 1.00 (0.83 to 1.19) |
| Calibration: PET augmented | n=544; $\text{events}_{3\gamma}$=50 | Slope 0.93 (0.59 to 1.35) | CITL −0.053 (−0.386 to 0.239); O/E 0.96 (0.72 to 1.22) |
| Calibration: Tau augmented MRI | n=358; $\text{events}_{3\gamma}$=47 | Slope 1.35 (0.87 to 2.00) | CITL −0.003 (−0.337 to 0.294); O/E 1.00 (0.76 to 1.26) |
| Broader tau family: Tabular Cox + tau | 40 contrasts, 40,000 draws | ΔIBS −0.002765 (−0.007616 to 0.002463) | ΔUno C 0.0730 (0.0018 to 0.1535) |
| Broader tau family: Forest + tau | 40 contrasts, 40,000 draws | ΔIBS −0.001418 (−0.005343 to 0.002171) | ΔUno C 0.0549 (−0.0524 to 0.1741) |
| Broader tau family: MRI Cox + tau | 40 contrasts, 40,000 draws | ΔIBS −0.002979 (−0.007282 to 0.001004) | ΔUno C 0.0825 (0.0100 to 0.1640) |
| PACC: C+A risk | 1049 people; 8557 observations | Annual change −0.309 (−0.390 to −0.228) | Fold sensitivity −0.316 (−0.397 to −0.235) |
| PACC: MRI-augmented risk | 1049 people; 8557 observations | Annual change −0.293 (−0.373 to −0.214) | Fold sensitivity −0.300 (−0.380 to −0.220) |
| Tabular: without mmse | 3 new contrasts; 2000 draws | ΔIBS 0.000028 (−0.000324 to 0.000350) | ΔUno C 0.0029 (−0.0066 to 0.0131) |
| Tabular: plus hippocampus | 3 new contrasts; 2000 draws | ΔIBS 0.000403 (−0.000362 to 0.001143) | ΔUno C 0.0076 (−0.0167 to 0.0342) |
| Tabular: compact tau | 3 new contrasts; 2000 draws | ΔIBS −0.003209 (−0.006212 to 0.000089) | ΔUno C 0.0742 (0.0180 to 0.1328) |
| Conditional censoring: MRI | Fixed predictions; Cox censoring | ΔIBS 0.000102 (−0.000100 to 0.000320) | Nominal conditional 95% interval; max weight ≤1.26 |
| Conditional censoring: TAU | Fixed predictions; Cox censoring | ΔIBS −0.002953 (−0.005351 to −0.000499) | Nominal conditional 95% interval; max weight ≤1.26 |

Note. All analyses are post hoc and internally evaluated. Calibration and PACC intervals are nominal 95%; PACC coefficients are annual change per SD of risk. Broader tau intervals adjust over the original 20 contrasts and both metrics, but not historical selection or the subsequently added sensitivity analyses. New tabular contrasts have their own three-comparison adjustment. C, seven clinical/cognitive variables; A, quantitative amyloid; M, MRI survival features; CITL, calibration-in-the-large (slope fixed at one); O/E, censoring-weighted observed/expected ratio. The compact tau reference uses age, sex, baseline PACC and amyloid; its augmented model adds tau. The hippocampus and MMSE sensitivities use the full-training C+A reference. Full fold estimates, selection scores, uncertainty and execution records are in Supplementary Code.

##### Table S6. Three-year pointwise Brier-score increments

Selected three-year Brier contrasts from the complete 20-comparison sensitivity

| Analysis / addition | n | Brier: reference → augmented | Difference | Adjusted interval |
| --- | --- | --- | --- | --- |
| MRI to C+A | 1059 | 0.09118 → 0.09137 | 0.000186 | −0.000561 to 0.000951 |
| MRI to C+A+V | 1059 | 0.09198 → 0.09222 | 0.000236 | −0.000390 to 0.000895 |
| PET to C+A+M | 544 | 0.08891 → 0.08883 | −0.000076 | −0.001897 to 0.001663 |
| Plasma to C+A | 696 | 0.09347 → 0.09287 | −0.000608 | −0.005000 to 0.003381 |
| Tau: tabular Cox | 358 | 0.11243 → 0.10610 | −0.006327 | −0.017233 to 0.004923 |
| Tau: survival forest | 358 | 0.11621 → 0.11266 | −0.003541 | −0.012056 to 0.004440 |
| Tau: MRI-based Cox | 358 | 0.11408 → 0.10711 | −0.006967 | −0.016373 to 0.001848 |

Note. The post-hoc sensitivity uses error at 1,095.75 days, the same frozen predictions and fold-training reverse-Kaplan–Meier weights as primary IBS. Negative differences favor augmentation. Intervals use 40,000 paired within-fold participant resamples and Bonferroni adjustment for all 20 original contrasts as one separate Brier family. All 20 adjusted intervals include zero; all draws were estimable. The full 20-row table and time-specific Brier curves are provided in Supplementary Code. These conditional intervals omit retraining/development uncertainty; the additional family does not correct all historical choices. Primary IBS and concordance results remain unchanged.

#### S4. Pooled OOF stacking sensitivity

The component-specific workflow remains the primary analysis. The pooled experiment retained the original five outer folds, seeds 13/29/47, modality eligibility and three-horizon cumulative-hazard features. Source contracts and membership checks confirmed that the same frozen expert generated its held-out training and test predictions. Within each fold and seed, three disjoint meta partitions covered every outer-training participant once, and each person's feature row came from an expert whose fitting and selection had excluded that person. After eligibility filtering, one head per predictor set was fitted to the pooled rows. PET features were restricted to the PET route and omitted from MRI, plasma and tau routes.

We reused complete FP32 features for both training and test inputs, retaining ridge $\alpha=10$ and learning median imputation and standardization on pooled training rows. A further independent validation layer for ordinary tuning on that OOF matrix would require regeneration of base predictions, so the head penalty remained fixed. At test time, the pooled head was applied separately to each component's feature vector before survival curves were averaged across three components and three seeds. Shared horizons and feature definitions leave calibration and dispersion free to differ among independently trained experts. All 180 heads were fixed before performance evaluation, while the CNNs remained frozen.

Per-fold pooled head training used 847–848 participants/191–192 events for MRI, 425–442/86–94 for PET, 549–567/127–136 for plasma, and 276–291/72–78 for tau. These are full-follow-up training events, distinct from events within three years. Evaluation retained the IBS grid, eligible outer-training censoring distribution and paired participants. Seven IBS contrasts used 40,000 within-fold draws with separate imaging (2), biomarker-extension (3) and pooling-design (2) families. The resulting intervals condition on the fitted models and specified families, leaving retraining uncertainty and historical analytic choices outside their coverage. Nominal conditional 95% intervals for absolute Uno concordance used 2,000 resamples; all four tau models had 1,969 estimable draws, with the entire draw omitted when any fold lacked comparable pairs.

Supplementary Code retains absolute results in aggregate_results/absolute_concordance.json. Paired OOF tau concordance increments were subsequently evaluated in the dated post-hoc checks below, separately from these absolute intervals.

##### Table S7. Pooled OOF stacking: all paired IBS contrasts

| Comparison / family | n | ΔIBS | Nominal 95% interval | Adjusted interval |
| --- | --- | --- | --- | --- |
| Add MRI / imaging | 1059 | +0.000001 | −0.000027 to +0.000032 | −0.000031 to +0.000037 |
| Add PET / imaging | 544 | −0.000026 | −0.000061 to +0.000006 | −0.000067 to +0.000010 |
| Add MRI to plasma / biomarker | 696 | −0.000003 | −0.000067 to +0.000062 | −0.000082 to +0.000075 |
| Add tau, no MRI / biomarker | 358 | −0.002765 | −0.005789 to +0.000301 | −0.006487 to +0.001005 |
| Add tau with MRI / biomarker | 358 | −0.002756 | −0.005870 to +0.000381 | −0.006536 to +0.001119 |
| Pooled vs split MRI / pooling | 1059 | −0.000022 | −0.000354 to +0.000310 | −0.000402 to +0.000358 |
| Pooled vs split PET / pooling | 544 | +0.000269 | −0.000558 to +0.001164 | −0.000671 to +0.001306 |

Note. Differences are augmented minus reference; lower IBS is better. MRI compares clinical + amyloid with the same predictors + MRI. PET compares clinical + MRI + amyloid with the same predictors + PET. The plasma comparison adds MRI to clinical + amyloid + plasma. Tau is added to clinical + amyloid, without/with MRI. Pooling comparisons contrast the pooled augmented model with its original FP32 component-specific augmented model on identical participants; they do not compare FP32 with the primary mixed-precision model. Adjustment uses the three distinct families defined above. All nominal and adjusted intervals include zero. The complete absolute metrics, fold summaries, training-support counts and frozen analysis code are supplied in Supplementary Code. No result was selected for reporting by its direction.

##### S4.1. Diagnostic of between-expert score heterogeneity

To describe heterogeneity among experts, we examined the three-year cumulative-hazard feature in each component's held-out training pool after OOF evaluation. Within every outer fold and seed, we decomposed total population variance into the sample-count-weighted variance of component means and the weighted mean of within-component variances. Their ratio describes the association of score variation with component membership. It is a distribution diagnostic, with outcome associations, causal attribution and new model fitting outside its scope; predictions remained unchanged, and the diagnostic was not used to select a primary experiment.

Between-component variance fractions were 98.5769%–99.9995% for MRI features in the MRI track (n=15 combinations of folds and seeds), 99.9872%–99.9998% for MRI features in the PET track (n=15), and 33.1050%–99.9996% for PET features in the PET track (n=15). Large fractions can arise from output offsets together with weak within-component variation, leaving programming error and anatomical information content unresolved. Raw-score pooling therefore couples fusion-training support with expert-score heterogeneity. We evaluated standardization as a separate post-hoc check specified before execution, as described below. Each transformation was learned in its training partition and locked for testing; outcome-based calibration would require its own leakage-safe fitting scheme. Removing baseline shifts alone leaves added prognostic value unestablished. Supplementary Code includes the diagnostic and complete aggregate results.

#### S5. Additional post-hoc analyses

The analyses below were specified as dated post-hoc amendments on 24 October 2026, after historical model development and the original evaluation. They retained the primary estimates and partitions and address internal sensitivity questions. Prospective confirmation and external validation remain outstanding. Supplementary Code includes each specification, aggregate result and numerical check, with per-family corrections covering the enumerated contrasts rather than all historical decisions.

##### S5.1. Sparse-event resampling and paired OOF concordance

We reconstructed the original tau contrasts from frozen predictions, using forty thousand paired participant resamples with seed 20261011 and the original interleaved fold/draw sequence. Point estimates and conditional intervals matched to numerical precision. IBS was also evaluated on exactly the concordance-estimable draws. Separate all-draw policies assigned zero increments only to undefined folds or renormalized the remaining fold weights. Weighting by comparable pairs instead summed within-fold IPCW pair numerators and denominators, retaining the separation of folds while changing the aggregation estimand. The original analysis omitted undefined draws and did not recode them as observed zeros. For the raw pooled tau models, paired concordance used 40,000 draws, seed 20261014 and the three-comparison biomarker family. The probability of sampling none of the events is $(66/70)^{70}=1.6263\%$, correcting the earlier approximation of 1.55%; the observed omission rate was 639/40,000 (1.5975%).

##### S5.2. Component score standardization

For each outer fold, seed, expert and feature, we learned the mean and population standard deviation from that expert's disjoint meta pool before filtering to a biomarker subset. We standardized these features before concatenation and applied the locked transform to the same expert's test features, using no outcomes. The pooled Cox head retained training-only imputation/scaling and $\alpha=10$. During prediction, each head was applied to three separate expert feature sets, then survival curves were averaged over components and seeds. The frozen FP32 checkpoints and eligibility sets were unchanged. Five incremental contrasts retained imaging $K=2$ and biomarker $K=3$ families, while two direct raw-versus-standardized comparisons used $K=2$. Each metric used 40,000 paired draws with seed 20261024. This transformation addresses scale differences while leaving biological calibration unestablished.

##### S5.3. Jointly measured biomarkers

To compare biomarkers in the same participants, we identified the intersection of eligible plasma and entorhinal tau measurements: 220 participants with 60 full-follow-up events and 26 by 1095.75 days. Four Cox models used clinical and cognitive predictors and amyloid alone, with plasma p-tau217, with tau, or with both. The outer assignments were retained. Three inner event/treatment-stratified folds selected $\alpha$ from 0.1/1/10 by minimum IBS plus one standard error, favoring the larger penalty. When the fixed grid began before the earliest inner-validation follow-up, we used the explicit IPCW Brier formula at those times, preserving the horizon; it matched the library wherever its convenience API accepted the grid. Four contrasts used $K=4$ separately by metric and 40,000 paired draws. Only 25,085 concordance draws were estimable in every fold, so alternative all-draw aggregation intervals are also retained in the aggregate record. Inference is restricted by the sparse overlap, leaving biomarker equivalence and population-wide superiority unresolved.

##### S5.4. Ridge objective, effective degrees of freedom and nested head tuning

The checked scikit-survival 0.27.0 code minimizes $\frac{-\ell(\beta)+\frac{\alpha}{2}\|\beta\|^2}{n}$ on standardized inputs with Breslow ties, where $\ell$ is the partial log likelihood, $\beta$ the standardized coefficients and $n$ the training sample size. With $\alpha=10$, the equivalent unnormalized objective penalizes the squared coefficient norm by a factor of five. Effective degrees of freedom were $tr\{I(\beta)[I(\beta) + \alpha I_p]^{-1}\}$, where $I(\beta)$ is the unpenalized observed information at the fitted coefficients and $I_p$ is the identity matrix. This diagnostic describes coefficient complexity, excluding the nonparametric baseline hazard. We calculated it from 360 hash-verified original fitted heads rather than inferring it from predictor counts or an assumed ratio; an independent calculation matched the installed optimizer Hessian. The three time-specific image features summarize the same curve and can be correlated. For nested tuning, each frozen expert's disjoint meta pool supported three-fold validation with every inner-validation participant excluded from expert fitting and selection. Ordinary tuning on pooled OOF rows would lose that guarantee because other experts can have seen those participants' outcomes. The four tuning contrasts therefore used the disjoint pools, K=4 separately by metric and 40,000 paired draws.

#### S5.5. Deformation-aware structural control

We verified existing forward nonlinear ANTs fields against saved scan receipts and computed Jacobian determinants on the original $128^3$, 1.5-mm template grid. Four fixed features summarized the mean log determinant in bilateral hippocampal atlas labels, the mean in the anterior parahippocampal label, and the whole-template-brain median and interquartile range. Each mask required positive finite coverage of 99%, with any exclusions reported. We retained the existing approximate Harvard-Oxford-to-2009c atlas bridge and kept anterior parahippocampal tissue distinct from entorhinal cortex. Models added these summaries to clinical-plus-amyloid and clinical-plus-amyloid-plus-native-volume references using the original outer folds and nested $\alpha$ selection. Two contrasts used K=2 separately by metric and 40,000 draws. This control tests limited summaries; full Jacobian-channel models, richer deformation information and an explanation of the original weak CNN increment remain outside its scope.

#### S5.6. Timing, selection and execution checks

Reconstruction with the original dated PACC rules showed that all ten excluded participants had one eligible post-landmark observation, while 1049 had at least two, giving 8557 observations. Distinct-day CDR intervals had a median of 418 days (interquartile range, 266–425), and the median interval from the first positive assessment to confirmation was 417 days. All 358 tau scans preceded or coincided with the landmark by 0–77 days, within 183 days (18 same-day, 340 earlier). We inspected PET manifest and cache schemas and eight retained source headers, which left voxel reference-region units and source-space brain masks unverified. The audit therefore leaves the recoverability of 288 excluded images and the anatomical location of nonfinite values unresolved. On synthetic $128^3$ inputs, the supplied image code completed four optimizer updates, validation, checkpoint saving, reload and inference, with identical predictions after reload. This verifies synthetic execution while leaving A4 image-training reproduction outstanding. Aggregate assertions cover all 90 original MRI/PET component partitions; individual membership digests remain private.

The fold IPCW Brier score is $\frac{1}{n}\sum_{i=1}^{n}[I(T_i \leq t, \delta_i = 1)\frac{\hat{S}_i(t)^2}{\hat{G}(T_i)} + I(T_i > t)\frac{(1 - \hat{S}_i(t))^2}{\hat{G}(t)}]$, summed over participants through the displayed mean. Discrete integration uses the fixed nine times and interval-length normalization. Administrative capping and the reverse-Kaplan–Meier tie convention match the original implementation, with positive weights retained without arbitrary clipping.

**Table S8. Original tau intervals under matched-estimability and all-draw sensitivity checks**

| Model | Metric and family | Original interval | Alternative interval |
| --- | --- | --- | --- |
| cox | IBS, K=3 | -0.006426 to 0.001022 | -0.006427 to 0.001003 |
| cox | Uno C, K=3 | 0.0211 to 0.1315 | 0.0208 to 0.1314 |
| mri | IBS, K=3 | -0.006125 to 0.000036 | -0.006128 to 0.000028 |
| mri | Uno C, K=3 | 0.0281 to 0.1423 | 0.0279 to 0.1420 |
| rsf | IBS, K=3 | -0.004360 to 0.001284 | -0.004361 to 0.001278 |
| rsf | Uno C, K=3 | -0.0250 to 0.1457 | -0.0247 to 0.1455 |

For IBS, the sensitivity uses the exact 39,361 concordance-estimable draws. For concordance, the sensitivity sets undefined fold increments to zero; this is a stated alternative statistic. The K=40 pair-weighted interval is −0.0046 to

0.1480 for tabular Cox and 0.0039 to 0.1644 for MRI-based Cox. Complete renormalized and pair-weighted results are in the aggregate record.

##### Table S9. Paired raw-OOF tau and training-only score-standardization analyses

| Comparison | n | ΔIBS (adjusted interval) | ΔUno C (adjusted interval) |
| --- | --- | --- | --- |
| Raw OOF tau without MRI | 358 | -0.002765 (-0.006459 to 0.000997) | 0.0730 (0.0217 to 0.1308) |
| Raw OOF tau with MRI | 358 | -0.002756 (-0.006545 to 0.001126) | 0.0746 (0.0210 to 0.1348) |
| Standardized OOF: MRI increment | 1059 | 0.000040 (-0.000223 to 0.000317) | 0.0044 (-0.0057 to 0.0152) |
| Standardized OOF: PET increment | 544 | -0.000440 (-0.001023 to 0.000117) | -0.0018 (-0.0167 to 0.0120) |
| Standardized OOF: MRI beyond plasma | 696 | -0.000107 (-0.000591 to 0.000390) | 0.0051 (-0.0087 to 0.0194) |
| Standardized OOF: Tau without MRI | 358 | -0.002765 (-0.006437 to 0.001020) | 0.0730 (0.0197 to 0.1307) |
| Standardized OOF: Tau with MRI | 358 | -0.002882 (-0.006531 to 0.000823) | 0.0696 (0.0175 to 0.1261) |
| Standardized minus raw: mri | 1059 | 0.000039 (-0.000222 to 0.000317) | 0.0043 (-0.0059 to 0.0154) |
| Standardized minus raw: pet | 544 | -0.000165 (-0.000822 to 0.000539) | 0.0080 (-0.0096 to 0.0256) |

Original raw OOF point estimates are preserved; new intervals use 40,000 draws. K=2 applies to MRI/PET and direct raw comparisons; K=3 to biomarker comparisons. Differences are augmented minus reference. Concordance intervals condition on all-fold comparable-pair support; the full record supplies all-draw alternatives. Different subsets are not head-to-head modality comparisons.

##### Table S10. Common-sample plasma and entorhinal-tau comparison

| Comparison | n | ΔIBS (K=4 interval) | ΔUno C (K=4 conditional interval) |
| --- | --- | --- | --- |
| base → plasma | 220 | -0.000588 (-0.003795 to 0.002176) | 0.0532 (-0.0099 to 0.1156) |
| base → tau | 220 | -0.000469 (-0.002643 to 0.001830) | 0.0403 (-0.0215 to 0.1004) |
| plasma → tau | 220 | 0.000118 (-0.002849 to 0.003202) | -0.0130 (-0.0864 to 0.0591) |
| tau → both | 220 | -0.000402 (-0.003058 to 0.001901) | 0.0216 (-0.0330 to 0.0778) |

All models used the same outer folds and the same 220 people, with 26 events by three years and 60 over full follow-up. Concordance was estimable in every fold for 25,085 of 40,000 draws. We therefore interpret the conditional intervals alongside the alternative aggregation. All reported intervals include zero. These results establish neither equivalence nor superiority.

##### Table S11a. Effective degrees of freedom of the original fitted heads

| Workflow | Track / model | Inputs | Coefficient EDF range |
| --- | --- | --- | --- |
| component | mri \| clinical_amyloid | 8 | 6.582–6.738 |
| component | mri \| clinical_mri_amyloid | 11 | 7.668–8.526 |
| component | tau \| base | 11 | 5.532–7.354 |
| component | tau \| plus_tau | 12 | 6.041–7.995 |
| raw_pooled | mri \| clinical_amyloid | 8 | 7.500–7.519 |
| raw_pooled | mri \| clinical_mri_amyloid | 11 | 8.618–9.452 |
| raw_pooled | pet \| clinical_amyloid | 8 | 6.976–7.080 |
| raw_pooled | pet \| clinical_mri_amyloid | 11 | 8.421–8.908 |
| raw_pooled | pet \| clinical_mri_amyloid_pet | 14 | 8.659–9.595 |
| raw_pooled | blood \| clinical_amyloid | 8 | 7.291–7.340 |
| raw_pooled | blood \| clinical_amyloid_blood | 9 | 8.185–8.232 |

| Workflow | Track / model | Inputs | Coefficient EDF range |
| --- | --- | --- | --- |
| raw_pooled | blood \| clinical_mri_amyloid_blood | 12 | 9.275–10.116 |
| raw_pooled | tau \| clinical_amyloid | 8 | 6.798–6.892 |
| raw_pooled | tau \| clinical_mri_amyloid | 11 | 7.803–8.630 |
| raw_pooled | tau \| clinical_amyloid_tau | 9 | 7.669–7.774 |
| raw_pooled | tau \| clinical_mri_amyloid_tau | 12 | 8.666–9.466 |

Computed directly from 360 hash-verified original fitted heads at alpha=10. Ranges span the corresponding folds, seeds and components. They exclude baseline-hazard complexity and are not a model-validity or sample-size certificate.

**Table S11b. Nested tuning confined to disjoint frozen-expert meta pools**

| Comparison | n | ΔIBS (K=4 interval) | ΔUno C (K=4 interval) |
| --- | --- | --- | --- |
| mri \| clinical_amyloid → clinical_mri_amyloid | 1059 | 0.000019 (-0.000306 to 0.000357) | 0.0066 (-0.0063 to 0.0208) |
| tau \| clinical_amyloid → clinical_amyloid_tau | 358 | -0.002802 (-0.006166 to 0.000456) | 0.0833 (0.0263 to 0.1455) |
| tau \| clinical_mri_amyloid → clinical_mri_amyloid_tau | 358 | -0.002955 (-0.006281 to 0.000276) | 0.0739 (0.0158 to 0.1358) |
| mri \| fixed_clinical_mri_amyloid → clinical_mri_amyloid | 1059 | 0.000000 (0.000000 to 0.000000) | 0.0000 (0.0000 to 0.0000) |

Each model uses its own training-only alpha selection. The 45 MRI-augmented heads selected alpha=10, so the direct fixed-versus-tuned augmented predictions are identical. Reference tuning can still change an incremental contrast. All fitted alpha choices and raw/effective dimensions are retained in the aggregate record.

**Table S12. Deformation-aware structural summary control**

| Comparison | n | ΔIBS (K=2 interval) | ΔUno C (K=2 interval) |
| --- | --- | --- | --- |
| base → deformation | 1059 | 0.000531 (0.000074 to 0.001022) | 0.0006 (-0.0153 to 0.0175) |
| volumes → volumes_deformation | 1059 | 0.000426 (-0.000034 to 0.000918) | 0.0023 (-0.0133 to 0.0176) |

The four summaries were fixed before extraction/evaluation. Reference and augmented fits use identical participants and original outer assignments, with nested alpha selection. This exploratory internal control is not a full Jacobian-channel CNN, pretrained encoder or independent validation. Excluded for nonpositive deformation support: 0.

### S6. Additional endpoint and validation sensitivities (25 October 2026)

The primary endpoint remains the date of confirmed progression, not initial onset. An assessment qualifying for baseline CDR may precede randomization. Censoring before a prediction horizon contributes zero to the IPCW Brier numerator rather than an event-free label; confirmation after the horizon counts as a later event under the defined endpoint. Training used all nine hazard intervals through day 1,640, not just the sparse early evaluation events.

We specified a separate day-730–1,095.75 IBS sensitivity before executing it. Frozen survival curves were interpolated at day 730 and integrated over that boundary and the original grid points above it. Training-derived reverse-Kaplan–Meier weights, the original folds and paired within-fold resampling were retained. All 20 original contrasts used 40,000 draws (seed 20261025) and a separate K=20 Bonferroni family; all adjusted intervals included zero. MRI, PET beyond clinical/MRI/amyloid, plasma and tau-added MRI differences were 0.000203 (−0.000417 to 0.000848), −0.000094 (−0.001709 to 0.001389), −0.000745 (−0.004326 to 0.002509) and −0.005953 (−0.014199 to 0.001568). This sensitivity does not replace primary IBS or estimate initial onset.

Reconstructed matched-subset null IBS values were 0.0427969428 for MRI, 0.0428165088 for PET, 0.0424810207 for plasma and 0.0534897298 for tau. IPA is 100 times one minus the ratio of participant-weighted model IBS to null IBS, calculated before display rounding. Tau IPA (%) was

7.34→12.51 for Cox, 4.41→7.06 for the forest and 6.08→11.65 for MRI Cox; these are descriptive improvements, with paired uncertainty reported separately.

All-draw concordance sums only within-fold weighted comparable-pair numerators and denominators, never cross-fold pairs. It retained 40,000/40,000 draws in the checked tau-Cox, tau-MRI and overlap contrasts. Tau points were 0.0670 (K=3 interval, 0.0148 to 0.1245) and 0.0775 (0.0213 to 0.1393); their K=40 intervals were −0.0046 to 0.1480 and 0.0039 to 0.1644. In the overlap, the original all-fold condition omitted 14,915/40,000 draws (37.3%); pair weighting gave −0.0120 (K=4, −0.0924 to 0.0660). This changes the aggregation estimand and does not establish conservative coverage or remove development uncertainty.

Existing sex-specific imaging ΔIBS estimates were: MRI women n=631, 0.000121 (nominal conditional 95% interval, −0.000109 to 0.000368); MRI men n=428, 0.000076 (−0.000286 to 0.000418); PET women n=385, −0.000084 (−0.000652 to 0.000445); PET men n=159, 0.000050 (−0.000921 to 0.001029). These diagnostics do not establish sex-equivalent effects, an interaction or transportability. No source-space geometry/head-size explanation of PET exclusions was tested.

All 90 component heads already used training-only imputation and StandardScaler. A preceding fixed affine component transformation canceled to within $2.632×10^{-12}$ in the rechecked training and test design matrices; no outcomes or new fits entered this check. This does not establish invariance for pooled experts. Joint standardization and leakage-safe tuning of a pooled head were not evaluated: ordinary inner validation on pooled OOF rows can inherit validation-outcome information through other experts. A further validation layer is needed. Aggregate outputs and the declared analysis code are in Supplementary Code.
