## Supplement 3 Analysis plan for "MRI and entorhinal tau PET for three-year risk prediction in preclinical Alzheimer’s disease"

This supplement presents the scientific content of the two dated plans. Editorial tasks, file handling and journal correspondence have been omitted. The dates describe the analysis history and do not indicate prospective registration.

The parent A4 trial is registered at ClinicalTrials.gov (NCT02008357). Its protocol is available at https://clinicaltrials.gov/study/NCT02008357.

#### Analysis plan • 26 November 2026

The investigators wrote this post hoc amendment after reviewing the parent results and editorial proposals and before calculating the new contrasts. Earlier outcomes informed model development. The three-year endpoint required confirmation at a second visit. These comparisons used the same cohort and do not constitute an independent replication.

Keep the original MRI question visible. The most informative question for this sample is what each measurement changes in risk ranking, probability error and a specified research decision. Head-to-head superiority would require identical people and comparable reference models. The trial cohort's treatment assignment is available at randomization but unavailable at recruitment. Use a new treatment-blind model for any illustration of screening before assignment. Interpret population risk as that of the trial mixture.

1. Use the five original outer folds and the original interval of 365–1095.75 days for integrated Brier score (IBS). The main report preserves its primary MRI comparison and separately labels exploratory tau. Reconstruct held-out losses from the frozen predictions. For clinical-to-amyloid, learned MRI, amyloid image, plasma and the three tau contrasts, calculate ΔIPA in percentage points as 100 × (IBS_reference – IBS_augmented) / IBS_null. Train the Kaplan–Meier null in each respective outer training population. Divide inside each paired bootstrap draw. Report nominal and seven-contrast Bonferroni intervals for this new family, conditional on all fitted objects. The observed amyloid increment is descriptive, not a validated clinical margin or a bound on another imaging representation.

2. Quantify net benefit for a hypothetical offer of additional research follow-up at three years, at thresholds of 5%, 10%, 15%, 20%, 25% and 30%. Show net benefit of refer-all, refer-none, both models and paired differences per 100 relative to the comparator. Use training-fold reverse Kaplan–Meier censoring, event left limit and horizon controls. Keep early censors in the denominator; report pointwise conditional intervals and flag low support. No threshold selection, treatment efficacy, net benefit after imaging cost or actual clinical decisions.

3. Add two trainable tabular controls: (a) all bilateral paired NeuroQuant regional volumes available in the source header, summed and divided by ICV on the exact baseline MRI day; (b) a documented visit-1 participant CFI total linked to an unambiguous screening day in the 183-day pre-landmark window. Compare with/without tau after CFI, in the same tau-complete patients. For the screening illustration, omit randomized treatment from both predictors. Keep model selection, median imputation and scaling within training. Fit ridge Cox models on the existing five folds and use the same three inner folds for both arms, a one-standard-error rule and penalties 0.1, 1 and 10. Distinguish a new panel sensitivity from the original MRI representation. No external data and no pretrained encoder.

4. For the new treatment-blind tau models, rank participants within held-out folds. Report risk groups, three-year dynamic AUC, selected proportions (1/2, 1/3 and 1/4), selected events, KM event risk, risk differences and screens per enrollee. Report a placebo-only descriptive sensitivity using frozen treatment-blind scores. Both decisions use the same budget. Conditional intervals are bootstrapped within folds with paired subjects. Document which cutoffs are held fixed and which are re-estimated. Translate placebo risk into a hypothetical equal-allocation event-driven design only under stated assumptions. Do not present sample size reduction, cost-effectiveness or benefit as achieved.

5. Record denominators, censoring support, undefined estimates, versions and input hashes. Publish only aggregates. Verify the aggregate results against original results where direct replay is possible. Use the older A4 analysis as context, not a new replication.

### Reporting amendment • 27 November 2026

This post hoc reporting amendment used the existing models and data. It did not add CNN training or an external sample. The original November 26 results remained available for comparison.

1. Preserve learned MRI versus clinical plus quantitative amyloid as the primary scientific comparison, explicitly within an exploratory secondary analysis. Treat the tau ROI and decision illustrations as post-hoc. Do not relabel anything as prospectively specified or remove development-exposure disclosure.

2. Restore baseline/subset and excluded-participant descriptions, native-volume controls, network architecture and actual full-follow-up training support; do not claim that three-year events were the only training events. Restore endpoint, censoring, model-regularization, scanner and sample-size sensitivity results already computed and verified. Preserve their original estimands and limitations.

3. Reconstruct the exact two 26 November tabular models using the unchanged five folds, seed and training-only selection only to recover their unsaved curves; require aggregate equality to the delivered results. Calculate paired intervals for Uno C, IBS and IPA for all nine displayed comparisons, and calibration for both arms. Use 20,000 within-fold paired draws for performance with a single nine-comparison sensitivity family separately by metric; retain nominal intervals and previous family intervals as provenance, not claim error control across all historical choices. Show valid resampling counts; report not-estimable states rather than replacing them. Use 2,000 paired bootstrap draws for descriptive calibration. No outer-driven model reselection.

4. Make descriptive calibration plots with actual fold-training censoring weights, joint intercept/slope and fixed-slope calibration-in-the-large. Compute membership overlap and event swaps under equal-capacity invitation rules; do not infer the source of the discrimination change without checking the predictions. Keep decision thresholds and capacities unchanged.

5. Distinguish data availability, conditional uncertainty, post-hoc development optimism and external validation. Do not claim equivalence from nonsignificance or select a clinical margin retrospectively.

New independent validation, prospective ROI locking, repeated end-to-end model redevelopment, comprehensive missing-image recovery and validated clinical utility require distinct work. Explain what existing sensitivity analyses can and cannot address.
