## Supplement 4 Reporting checklist for "MRI and entorhinal tau PET for three-year risk prediction in preclinical Alzheimer’s disease"

Pages in the preprint PDF • Abstract 1 · Introduction 2 · Methods 2 · Results 6 · Discussion 11 · Limitations and next steps 12 · Conclusions 12 · Declarations 13 · References 14

#### TRIPOD+AI for model development and internal evaluation

Collins et al. BMJ 2024, 385, e078378. https://doi.org/10.1136/bmj-2023-078378. The table groups related items using the original checklist identifiers.

| Item | Topic | Manuscript section(s) | What the report covers |
| --- | --- | --- | --- |
| 1 | Title, target and outcome | Title; Abstract | The title and abstract identify the prognostic question. |
| 2 | Abstract | Title; Abstract | The abstract reports the cohort, design, outcome and paired estimates. See Discussion for limitations. |
| 3a–b, 4 | Background, population, user, objectives | Introduction | The intended use is to plan research follow-up. |
| 3c | Health inequalities | Discussion; Conclusions | Sparse representation; access barriers not quantified. |
| 5a, 6a–b | Data sources, setting, eligibility | Methods; Results; Supplement 1/2 | The A4 registry and the first supplement describe recruitment and eligibility. |
| 5b | Dates of collection | Methods; Results; Supplement 1/2 | Post-landmark window reported; exact subset calendar dates not available. Parent registry documents accrual. |
| 6c | Treatment handling | Methods; Results; Supplement 1/2 | Separate screening model excludes assignment. |
| 7 | Data preparation and quality | Methods; Results; Supplement 1/2 | Automated image thresholds reported; complete independent anatomical review and PET quantitative calibration not established. |
| 8a | Outcome and time horizon | Methods; Results; Supplement 1/2 | Methods: second-visit confirmation; censoring and horizon. |
| 8b–c | Outcome assessment and blinding | Methods; Results; Supplement 1/2 | CDR recorded independently of later prediction; assessor demographics and additional blinding by subgroup unavailable. |
| 9a–b | Predictor selection and definition | Methods; Results; Supplement 1/2 | Post-hoc entorhinal selection identified; measurement timing in Methods. |
| 9c | Subjective assessments | Methods; Results; Supplement 1/2 | Participant self-report; individual assessor characteristics not available. |
| 10 | Analysis size | Methods; Results; Supplement 1/2 | Retrospective cohort; full/3-year training support and signal/parameter scenarios reported, not proof of CNN adequacy. |
| 11 | Missing data | Methods; Results; Supplement 1/2 | Main Table 1 and Supplement 1 S1 give availability, early censoring and subset/complement SMDs; recoverability of excluded PET signal is unknown. |
| 12a–c | Development and internal validation | Methods; Results; Supplement 1/2 | Expert/head/test separation and tabular tuning specified; Supplement 1 S2 and software supply exact settings. |

| Item | Topic | Manuscript section(s) | What the report covers |
| --- | --- | --- | --- |
| 12d | Heterogeneity | Methods; Results; Supplement 1/2 | Supplement 2 Table S4 contains manufacturer/selected subgroup sensitivities; full site transport is not established. |
| 12e | Performance metrics | Methods and Results | See also Figure 2 and S3–S5. |
| 12f | Model updating after evaluation | Methods; Results; Supplement 1/2 | We did not recalibrate models on the test data. |
| 12g | Generating predictions | Methods; Results; Supplement 1/2 | Locked curves and new heads; code supplement. |
| 13 | Class imbalance | Methods; Results; Supplement 1/2 | No minority oversampling; survival censoring and stratification described in S2. |
| 14 | Fairness | Discussion; Conclusions | No validated fairness or equity claim; descriptive selection limits. |
| 15 | Output and cutoffs | Methods; Results; Supplement 1/2 | Survival curves, ranking and threshold scenarios. |
| 16 | Development versus evaluation setting | Methods; Results; Supplement 1/2 | Internal folds of the same study; not a separate population. |
| 17 | Ethics | Declarations | Statements: ethics and parent consent. |
| 18a–b | Funding and interests | Declarations | See competing interests and parent-study credits. |
| 18c–d | Protocol and registration | Declarations | Secondary plan not prospectively registered; parent registration is distinct. |
| 18e–f | Data and code sharing | Methods; Results; Supplement 1/2 | Governed individual data; aggregate software supplement. |
| 19 | Patient and public involvement | Methods; Results; Supplement 1/2 | Patient and public involvement statement. |
| 20a–b | Participant flow and characteristics | Results; Tables 1/2; Figures 1–4; Supplements 1/2 | Supplement S1 and separate flow diagram. |
| 20c | Evaluation versus development | Methods; Results; Supplement 1/2 | Fold membership matched; full stratified demographic tables not available for all contrasts. |
| 21 | Development and evaluation support | Results; Tables 1/2; Figures 1–4; Supplements 1/2 | Full-follow-up and three-year events distinguished; expert/head support in text, supplements and aggregate artifacts. |
| 22 | Model specification and access | Declarations | Code/configurations; no downloadable individual risks or clinical weights. |
| 23a | Model performance | Results; Tables 1/2; Figures 1–4; Supplements 1/2 | All nine pairs and 18 calibration arms reported; original sensitivity families remain separately labelled in Supplement 2. |
| 23b | Heterogeneity results | Methods; Results; Supplement 1/2 | Within-fold estimates and restricted manufacturer stress tests, not an independent site-out evaluation. |
| 24 | Updated model results | Methods; Results; Supplement 1/2 | Not applicable: no external update or recalibration. |
| 25–26 | Interpretation and limitations | Discussion; Conclusions | Post-hoc selection, ascertainment, limited representativeness. |
| 27a–c | Use, missing inputs and next steps | Discussion; Conclusions | Not a deployable individual-risk tool; no workflow or usability claim. |

#### STROBE for cohort studies

STROBE cohort checklist (https://www.strobe-statement.org/checklists/). We examined prognosis in a trial cohort. Treatment assignment was a predictor in one set of models.

| Item | Topic | Manuscript section(s) | Coverage |
| --- | --- | --- | --- |
| 1 | Title and abstract | Title; Abstract | The abstract reports the cohort, design, outcome and paired estimates. See Discussion for limitations. |
| 2–3 | Rationale and objectives | Methods; Results; Supplement 1/2 | Introduction: rationale and principal scientific contrast. |
| 4–5 | Design and setting | Methods; Results; Supplement 1/2 | Methods: design, source, eligibility and post-hoc history. |
| 6 | People and follow-up | Methods; Results; Supplement 1/2 | Results: staged exclusions, event counts and follow-up; Table 1/Figure 1. |
| 7–8 | Variables and measurement | Methods; Results; Supplement 1/2 | Methods: exact reference and measurement definitions. |
| 9 | Bias | Methods; Results; Supplement 1/2 | Discussion: selection, QC, timing, development uncertainty and external limits. |
| 10 | Study size | Methods; Results; Supplement 1/2 | Results: staged exclusions, event counts and follow-up; Table 1/Figure 1. |
| 11 | Quantitative variables | Methods; Results; Supplement 1/2 | Methods: CFI timing and complete regional panel. |
| 12a–e | Statistical methods, missingness, censoring, subgroup/sensitivity analysis | Methods; Results; Supplement 1/2 | Methods: evaluation definitions and training censoring. |
| 13a–c | Stages, exclusions and flow diagram | Methods; Results; Supplement 1/2 | Results: staged exclusions, event counts and follow-up; Table 1/Figure 1. |
| 14a–c | Characteristics, missingness and follow-up | Results; Tables 1/2; Figures 1–4; Supplements 1/2 | Results: staged exclusions, event counts and follow-up; Table 1/Figure 1. |
| 15 | Outcome events | Results; Tables 1/2; Figures 1–4; Supplements 1/2 | Results/Table 2: explicit reference, n and paired intervals. |
| 16a–c | Main results and absolute risk | Results; Tables 1/2; Figures 1–4; Supplements 1/2 | Results: calibration for both models; Figure 3 and Supplement 1 S4. |
| 17 | Other analyses | Results; Tables 1/2; Figures 1–4; Supplements 1/2 | Results: decision curves, equal-capacity yield and trial-size figures. |
| 18 | Main findings | Methods; Results; Supplement 1/2 | Results: decision curves, equal-capacity yield and trial-size figures. |
| 19–21 | Limitations, interpretation and generalizability | Discussion; Conclusions | Discussion: selection, QC, timing, development uncertainty and external limits. |
| 22 | Funding and role | Declarations | Statements: funding and separate parent acknowledgments. |

### Risk-of-bias considerations

We used PROBAST+AI to identify concerns for the reader to consider. This is a narrative review of those concerns. Moons et al. BMJ 2025, 388, e082505. https://doi.org/10.1136/bmj-2024-082505

| Area | Known concern | What was done / what remains |
| --- | --- | --- |
| Population and selection | Trial volunteers; predominantly White; missing modalities and follow-up | Describe samples/SMDs and existing sensitivities; no representative external cohort. |
| Predictors | Post-hoc entorhinal selection; source PET scale/NeuroQuant version limitations | Exact timing/reference documented; no backdated ROI prespecification or quantitative equivalence. |
| Outcome | Confirmation lag and incomplete death ascertainment | Endpoint alternatives retained; no adjudicated dementia or reliable competing-risk claim. |
| Analysis and precision | Historical outcome-informed development; small expert/head pools; conditional intervals | Common comparison families, calibration, tuning/EDF checks; full-development and external uncertainty not solved. |
| Applicability | No demonstrated clinical utility, fairness or transport | Invitation scenarios remain hypothetical; no deployment recommendation. |
