## Supplementary material for "MRI and entorhinal tau PET for three-year risk prediction in preclinical Alzheimer’s disease": Analysis code and aggregate data: DISTRIBUTION_TERMS.md

# Distribution terms and third-party dependencies

This code copy accompanies a scientific manuscript for author/reviewer inspection and reproducibility. No new open-source license is granted by the editing assistant. Copyright remains with the relevant code authors; obtain their permission and an explicit license for redistribution or reuse beyond rights already granted. Public release terms remain for the authors to confirm. The A4/LEARN agreement governs controlled data separately and is not replaced by this file.

Third-party libraries are installed through the requirements files under their own licenses and are not vendored here. No pretrained third-party weights, source images or controlled participant data are distributed. Three original machine-specific defaults were adapted only for portability, with both hashes recorded. The current analysis remains exploratory; the software is not validated for clinical decision making.
