## Supplementary material for "MRI and entorhinal tau PET for three-year risk prediction in preclinical Alzheimer’s disease": Analysis code and aggregate data: build_figures.py

```
"""Publication figures drawn only from audited aggregate numerical results."""
from pathlib import Path
import json,csv,shutil
import matplotlib
matplotlib.use('Agg')
import matplotlib.pyplot as plt
from matplotlib.patches import FancyBboxPatch
import numpy as np

import argparse
p=argparse.ArgumentParser();p.add_argument('--output',required=True);args=p.parse_args()
ROOT=Path(__file__).resolve().parent
RES=ROOT.parent/'aggregate_results';OUT=Path(args.output);OUT.mkdir(parents=True,exist_ok=True)
R=lambda p:json.loads(Path(p).read_text(encoding='utf8'))
tau=R(RES/'tau_bootstrap.json');cal=R(RES/'calibration.json');curves=R(RES/'calibration_curves.json');D=R(ROOT/'aggregate_evidence.json')
plt.rcParams.update({'font.family':'Arial','font.size':9,'axes.spines.top':False,'axes.spines.right':False,'pdf.fonttype':42,'ps.fonttype':42,'svg.fonttype':'none','axes.linewidth':.7,'savefig.facecolor':'white'})
NAVY='#18384F';TEAL='#007C83';ORANGE='#AD5716';GRAY='#53616B';manifest=[]
def save(fig,name):
    for ext in ['pdf','svg','png','tiff']:
        kw={'dpi':200 if ext=='png' else 600} if ext in ['png','tiff'] else {}
        if ext=='tiff':kw['pil_kwargs']={'compression':'tiff_lzw'}
        fig.savefig(OUT/f'{name}.{ext}',**kw)
    manifest.append({'name':name,'size_inches':fig.get_size_inches().tolist(),'data':'audited aggregate estimates','no_synthetic_research_images':True});plt.close(fig)

fig=plt.figure(figsize=(7.1,6.25));ax=fig.add_axes([.025,.03,.95,.95]);ax.set(xlim=(0,1),ylim=(0,1));ax.axis('off')
def box(x,y,w,h,text,fc='white',size=8.3):
    ax.add_patch(FancyBboxPatch((x,y),w,h,boxstyle='round,pad=.006',facecolor=fc,edgecolor=NAVY,lw=.7));ax.text(x+w/2,y+h/2,text,ha='center',va='center',fontsize=size,color=NAVY,linespacing=1.3)
def arrow(x,y,xx,yy):ax.annotate('',xy=(xx,yy),xytext=(x,y),arrowprops={'arrowstyle':'->','lw':.8,'color':GRAY})
ax.text(.01,.98,'a  Cohort and overlapping subsets',fontweight='bold',color=NAVY)
box(.015,.865,.425,.08,'A4 source participants: 1,169')
box(.015,.68,.425,.10,'Initial endpoint cohort: 1,106\n63 excluded: no post-index CDR follow-up')
arrow(.225,.865,.225,.795)
box(.015,.485,.425,.115,'Final MRI cohort: 1,059\n239 events overall; 104 by 3 years',fc='#F1F7F7')
arrow(.432,.68,.432,.612)
ax.text(.025,.641,'20 linkage; 3 CDR-zero; 1 follow-up; 2 timing\n21 automated MRI-QC exclusions',fontsize=7.0,color=GRAY,va='center')
box(.015,.29,.425,.14,'Overlapping subsets (n / 3-year events)\nAmyloid PET images: 544 / 50\nPlasma: 696 / 69; entorhinal tau: 358 / 47\nAll four: 109; no four-modality model',size=8)
arrow(.225,.485,.225,.442)
ax.text(.515,.98,'b  One outer fold and component',fontweight='bold',color=NAVY)
box(.525,.855,.45,.09,'Outer training: 847–848 MRI participants\nOuter test: 211–212 (held out)',size=8.3)
box(.525,.665,.205,.105,'Expert pool\n564–566\n80:20 fit/stop',size=8.1)
box(.775,.665,.20,.105,'Fusion pool\n282–283\nDisjoint people',size=8.1)
arrow(.63,.855,.63,.782);arrow(.87,.855,.87,.782)
box(.525,.48,.205,.11,'Select duration/rate\nRefit full expert pool\nLock that expert',size=7.7)
arrow(.63,.665,.63,.603)
box(.775,.48,.20,.11,'Expert features\nFit paired head\nMatched references',size=7.5)
arrow(.736,.535,.765,.535);arrow(.875,.665,.875,.603)
box(.525,.295,.45,.115,'Same expert + same head → outer-test curve\nAverage final curves from 3 components × 3 seeds\nNo cross-component feature averaging',fc='#F1F7F7',size=8)
arrow(.875,.48,.875,.422)
ax.text(.01,.205,'c  Timing and endpoint',fontweight='bold',color=NAVY)
ax.plot([.05,.94],[.13,.13],color=GRAY,lw=1.2)
for x,label in [(.22,'MRI/PET and\npre-landmark predictors'),(.50,'Randomization = landmark\nCDR = 0; risk time starts'),(.77,'First CDR ≥0.5'),(.94,'Next CDR ≥0.5\nEvent is confirmed')]:
    ax.plot(x,.13,'o',color=TEAL,ms=4);ax.text(x,.10 if x<.6 else .16,label,ha='center',va='top' if x<.6 else 'bottom',fontsize=7.1,color=NAVY)
ax.text(.40,.17,'≤183 days',fontsize=7.4,color=GRAY,ha='right')
save(fig,'Fig1')

chosen=[]
for track,basearm,aug,label,n in [('mri','clinical_amyloid','clinical_mri_amyloid','+MRI vs. C+A',1059),('mri','clinical_volumes_amyloid','clinical_volumes_mri_amyloid','+MRI vs. C+A+V',1059),('pet','clinical_mri_amyloid','clinical_mri_amyloid_pet','+PET vs. C+A+M',544),('mri','blood_clinical_amyloid','blood_clinical_amyloid_blood','+Plasma vs. C+A',696)]:
    c=next(v for v in D['analysis'][track]['comparisons'] if v['base']==basearm and v['augmented']==aug);chosen.append((f'{label} (n={n})',c))
for key,label in [('cox','+Tau vs. C+A (Cox)'),('rsf','+Tau vs. C+A (RSF)'),('mri','+Tau vs. C+A+M (Cox)')]:
    v=tau['models'][key];chosen.append((label+' (n=358)',{f'delta_{metric}_mean':v['delta_'+metric] for metric in ['ibs','uno']}|{f'delta_{metric}_bonferroni_ci':v['intervals']['3'][metric] for metric in ['ibs','uno']}))
fig,axs=plt.subplots(1,2,figsize=(7.1,3.75),sharey=True,gridspec_kw={'wspace':.27})
for j,(ax,metric) in enumerate(zip(axs,['ibs','uno'])):
    for i,(label,c) in enumerate(chosen):
        value=c[f'delta_{metric}_mean'];lo,hi=c[f'delta_{metric}_bonferroni_ci'];ax.errorbar(value,i,xerr=[[value-lo],[hi-value]],fmt='o' if j==0 else 's',color=TEAL if i<4 else ORANGE,ms=4,capsize=2,lw=1)
    ax.axvline(0,color=GRAY,ls='--',lw=.8);ax.set_yticks(range(len(chosen)),[x[0] for x in chosen]);ax.grid(axis='x',color='#E3E7EA',lw=.5);ax.tick_params(axis='y',length=0,labelsize=8)
axs[0].invert_yaxis();axs[0].set_xlabel('Δ integrated Brier score\nLower favors addition');axs[1].set_xlabel('Δ Uno concordance\nHigher favors addition');axs[0].set_xlim(-.0072,.002);axs[1].set_xlim(-.055,.17)
for ax,label in zip(axs,['a','b']):ax.text(0,1.035,label,transform=ax.transAxes,fontweight='bold')
fig.subplots_adjust(left=.38,right=.985,top=.93,bottom=.22);save(fig,'Fig2')
with (OUT/'figure2_source.csv').open('w',newline='',encoding='utf-8') as f:
    w=csv.writer(f);w.writerow(['comparison','metric','estimate','adjusted_lower','adjusted_upper']);w.writerows([[lab,m,c[f'delta_{m}_mean'],*c[f'delta_{m}_bonferroni_ci']] for lab,c in chosen for m in ['ibs','uno']])

fig,axs=plt.subplots(2,3,figsize=(7.1,4.5),gridspec_kw={'height_ratios':[3,1],'hspace':.15,'wspace':.28})
for j,(key,label) in enumerate([('clinical_mri_amyloid','MRI augmented'),('pet_augmented','PET augmented'),('tau_augmented','Tau augmented MRI')]):
    v=cal['models'][key];ax=axs[0,j];loax=axs[1,j];ax.plot([0,.5],[0,.5],color=GRAY,lw=.7,ls='--')
    cv=curves['models'][key]; color=TEAL if j<2 else ORANGE
    ax.fill_between(cv['risk'],cv['lower'],cv['upper'],color=color,alpha=.16,lw=0)
    ax.plot(cv['risk'],cv['calibration'],color=color,lw=1.1)
    for point in v['bins']:
        y=point['observed_ipcw_fraction'];l,h=point['observed_ci95'];ax.errorbar(point['predicted_ipcw_mean'],y,yerr=[[y-l],[h-y]],fmt='o',color=TEAL if j<2 else ORANGE,capsize=3,ms=4,lw=1)
    ax.set(xlim=(0,.5),ylim=(0,.8));ax.tick_params(labelbottom=False);ax.set_title(f'{chr(97+j)}  {label}\nn={v["n"]}; 3-year events={v["events_3y"]}',fontsize=8.6,loc='left')
    edges=v['risk_distribution']['edges'];hist=v['risk_distribution']['counts'];loax.bar(edges[:-1],hist,width=np.diff(edges),align='edge',color='#89AFB3' if j<2 else '#CF9B74',edgecolor='white',lw=.4);loax.set(xlim=(0,.5),xlabel='Predicted 3-year risk');loax.tick_params(labelsize=7)
    tail=sum(hist[10:]);loax.text(.98,.92,f'Risk >0.5: {tail}',transform=loax.transAxes,ha='right',va='top',fontsize=6.9,color=GRAY)
axs[0,0].set_ylabel('IPCW observed event fraction');axs[1,0].set_ylabel('Participants',fontsize=8)
fig.subplots_adjust(left=.09,right=.985,top=.87,bottom=.12);save(fig,'Fig3')

(OUT/'manifest.json').write_text(json.dumps(manifest,indent=2),encoding='utf8')
```
