## Supplementary material for "MRI and entorhinal tau PET for three-year risk prediction in preclinical Alzheimer’s disease": Analysis code and aggregate data: build_graphical_abstract.py

```
"""Vector graphical abstract from existing aggregate estimates; no synthetic study images."""
from pathlib import Path
import json
import matplotlib
matplotlib.use('Agg')
import matplotlib.pyplot as plt
from matplotlib.patches import FancyBboxPatch,Circle
import argparse
p=argparse.ArgumentParser();p.add_argument('--output',required=True);args=p.parse_args()
ROOT=Path(__file__).resolve().parent
OUT=Path(args.output);OUT.mkdir(parents=True,exist_ok=True)
D=json.loads((ROOT/'graphical_abstract_evidence.json').read_text(encoding='utf-8'))
plt.rcParams.update({'axes.linewidth':.7,'font.family':'Arial','font.size':9,'pdf.fonttype':42,'ps.fonttype':42,'svg.fonttype':'none'})
navy='#15384D';teal='#007E87';orange='#B26022';muted='#536572';line='#D5DFE5'
fig=plt.figure(figsize=(12,6));ax=fig.add_axes([0,0,1,1]);ax.set(xlim=(0,120),ylim=(0,60));ax.axis('off')
def text(x,y,s,size=10,color=navy,weight='normal',ha='left'):ax.text(x,y,s,fontsize=size,color=color,fontweight=weight,ha=ha,va='center',linespacing=1.35)
def box(x,y,w,h,fc='white',ec=line):ax.add_patch(FancyBboxPatch((x,y),w,h,boxstyle='round,pad=0,rounding_size=.8',facecolor=fc,edgecolor=ec,lw=.9))
text(4,55.6,'Can biomarkers improve prognosis before cognitive impairment?',19,weight='bold')
text(4,51.3,'A4 study  |  Amyloid-positive, cognitively unimpaired older adults',11,color=muted)
box(4,13,29,33,fc='#F4F8FA');box(36,13,28,33,fc='#F4F8FA');box(67,13,49,33)
for x,num,title in [(6,'01','COHORT'),(38,'02','EVALUATION'),(69,'03','INCREMENTAL VALUE')]:text(x,43,num,10,color=teal,weight='bold');text(x+5,43,title,10,weight='bold')
for x in [8,12,16,20,24,28]:
 ax.add_patch(Circle((x,37),.65,color=teal));ax.plot([x,x],[36,33.8],lw=2.4,color=teal);ax.plot([x-1,x+1],[35.2,35.2],lw=1.5,color=teal)
text(7,29,'1,059',25,weight='bold');text(7,24.4,'participants',11,color=muted)
text(7,20,'104 events by 3 years (239 overall)',10,weight='bold');text(7,15.7,'Global CDR ≥0.5 at two consecutive visits',8.3,color=muted)
text(39,36,'Clinical + cognitive measures',10,weight='bold');text(39,32.9,'and quantitative amyloid',9.5)
text(39,30.5,'(+ MRI in PET/tau comparisons)',8,color=muted)
ax.annotate('',xy=(50,26),xytext=(50,28.8),arrowprops={'arrowstyle':'->','color':teal,'lw':1.4})
box(39,21.8,22,4.2,fc='#E3F0F0',ec='#BBD6D6');text(50,23.9,'Add one information source',9,color=teal,ha='center',weight='bold')
text(39,18.4,'Matched comparisons • 5 outer folds',8.6);text(39,15.3,'Error • discrimination • calibration',8.6,color=muted)
plot=fig.add_axes([.756,.323,.183,.245]);rows=[]
for track,base,aug,lab in [('mri','clinical_amyloid','clinical_mri_amyloid','MRI'),('pet','clinical_mri_amyloid','clinical_mri_amyloid_pet','Amyloid PET'),('mri','blood_clinical_amyloid','blood_clinical_amyloid_blood','Plasma p-tau217')]:
 c=next(c for c in D['analysis'][track]['comparisons'] if c['base']==base and c['augmented']==aug);rows.append((lab,c))
rows.append(('Entorhinal tau*',D['tau_multiplicity']['mri']['difference']))
for y,(lab,c) in enumerate(rows):
 m=c['delta_ibs_mean']*1000;lo,hi=[v*1000 for v in c['delta_ibs_bonferroni_ci']];co=orange if y==3 else teal
 plot.errorbar(m,y,xerr=[[m-lo],[hi-m]],fmt='o',color=co,ms=5,capsize=3,lw=1.5)
 text(69,31.86-y*3.42,lab,9.3,color=co,weight='bold' if y==3 else 'normal')
plot.axvline(0,color=muted,lw=.8,ls='--');plot.set_xlim(-7,2);plot.set_ylim(3.65,-.65);plot.set_yticks([]);plot.set_xticks([-6,-3,0]);plot.tick_params(labelsize=8);plot.set_xlabel('ΔIBS × 10³',fontsize=8,labelpad=2)
for s in ['top','right','left']:plot.spines[s].set_visible(False)
text(69,37.4,'Prediction error: lower favors addition',9.4,weight='bold')
text(69,15.1,'*Tau: 358 participants; exploratory ranking signal; uncertain risk accuracy',8.1,color=muted)
box(4,3,112,7.6,fc=navy,ec=navy)
text(60,8.3,'Tested image features added little; tau ranking merits independent evaluation',12,color='white',weight='bold',ha='center')
text(60,5,'Internal, post hoc analyses  •  Conditional adjusted intervals  •  Different matched modality subsets',8.6,color='#D8E5EC',ha='center')
for ext in ['pdf','svg','png','tiff']:
 kw={'dpi':300 if ext=='png' else 600} if ext in ['png','tiff'] else {}
 if ext=='tiff':kw['pil_kwargs']={'compression':'tiff_lzw'}
 fig.savefig(OUT/('Graphical_Abstract.'+ext),**kw)
plt.close(fig)
(OUT/'graphical_abstract_manifest.json').write_text(json.dumps({'name':'Graphical_Abstract','size_inches':[12,6],'png_pixels':[3600,1800],'png_dpi':300,'tiff_dpi':600,'source':'aggregate_evidence.json: MRI/PET/plasma paired contrasts; tau_multiplicity/mri','display_only':True,'caption':'Conditional Bonferroni-adjusted ΔIBS estimates. MRI and plasma add to clinical/cognitive predictors plus quantitative amyloid; PET and tau add to that set plus MRI. MRI/plasma, PET and tau use eight-, seven- and three-contrast families. Subsets overlap and differ in size. Internal exploratory comparisons; not a clinical decision aid.'},ensure_ascii=False,indent=2),encoding='utf-8')
print('Redesigned vector graphical abstract exported.')
```
