## Supplementary material for "MRI and entorhinal tau PET for three-year risk prediction in preclinical Alzheimer’s disease": Analysis code and aggregate data: README.md

# Exploratory A4 multimodal prognosis: code and aggregate evidence

Revision v5, finalized 14 October 2026. This is Online Resource 3 for **Incremental prognostic value of imaging and biomarkers in amyloid-positive, cognitively unimpaired older adults: an exploratory A4 analysis**.

The article studies confirmed global CDR progression in cognitively unimpaired, amyloid-positive A4 participants. It compares clinical/cognitive models with quantitative amyloid, image-derived MRI/PET survival features, plasma p-tau217 and bilateral entorhinal tau. This is an internal, post-hoc research evaluation, not a deployable clinical predictor or independent external validation.

## Three levels of reproduction

1. **Aggregate replay (no restricted data):** verify package hashes, check the reported numerical conclusions, export the updated estimates and rebuild all three figures plus the graphical abstract from aggregate evidence. This checks transformations and displays; it cannot verify individual input records.
2. **Statistical re-execution (authorized inputs):** rerun the new paired bootstrap, descriptive calibration, IPA, cognitive mixed models, nested tabular sensitivities and selection/censoring analyses. These commands require the original frozen participant-level predictions and prepared records. Fixed-prediction bootstrap uncertainty excludes model-development variability.
3. **Model reconstruction (authorized prepared images/tables):** `run_models.py` calls the original training/tuning and paired expert/head implementation included in `source_snapshot`. It supports the scalar, tau, MRI and PET tracks. Full image retraining was not performed for this revision. Exact historical reconstruction additionally requires source-release agreement, prepared cache/metadata, split definitions, hardware/library alignment and original lineage receipts. This archive does not download or license those inputs.

## Installation

Use Python 3.11 in a virtual environment. Install PyTorch 2.5.1 first, with the CPU or appropriate CUDA build from the official PyTorch instructions. The original image run used `2.5.1+cu121` on an NVIDIA GeForce RTX 4060 Laptop GPU. Then run:

```text
python -m pip install -r requirements-analysis.txt
python synthetic_check.py
python replay_aggregates.py --output replay
python figure_sources/build_figures.py --output replay/figures
python figure_sources/build_graphical_abstract.py --output replay/figures
```

The pinned versions record the actual local environment; a fresh dependency installation on every platform has not been tested. ANTs preprocessing separately needs `requirements-preprocessing.txt` and the same template/mask assets; see `REPRODUCING_RESTRICTED_DATA.md`. The synthetic check covers a 128³ image forward pass, monotone curves, IPCW/IBS agreement, tied-risk/time concordance, feature leakage guards and calibration numerics. It does not establish scientific validity or training reproducibility.

## Archive contents

- `source_snapshot/`: original model, endpoint, preprocessing and evaluation modules plus their local import closure (94 Python files). Three machine-specific default paths were replaced by explicit environment/caller paths. No numerical/model logic was changed in these adaptations. Both original and distributed hashes are in `source_snapshot_manifest.json`.
- `revision_analyses/`: the executable analysis scripts. They use the bundled source modules, not an unverified installed project copy.
- `run_models.py`: portable CLI around original fitting code, with validation as the default action. Writes individual outputs only into the caller's local output directory.
- `aggregate_results/`: newly executed summaries; `prior_aggregate_results/`: earlier aggregate context. The historical `tau_multiplicity.json` is retained for reconciliation only; **the 40,000-draw `aggregate_results/tau_bootstrap.json` supersedes its 2,000-draw intervals**.
- `figure_sources/`: deterministic plotting scripts and aggregate inputs, including every selected plotted estimate.
- `checks/`: actual execution receipts and numerical replay checks. Passing a code check is not author approval, journal acceptance or external validation.
- `MANIFEST_SHA256.json`: distributed file integrity. A SHA256 is an integrity identifier, not scientific validation.

## Main revision findings

All three original tau contrasts have multiplicity-adjusted IBS intervals including zero after 40,000 draws. The two Cox-based tau concordance signals remain positive, including the broader 40-contrast sensitivity. The new compact tau model also has an uncertain adjusted IBS difference. Clinical-plus-amyloid risk predicts subsequent PACC decline without requiring the image features. The MMSE-omission, single-hippocampus and measured-censoring sensitivities are reported regardless of direction. These findings qualify probability accuracy, ranking and cognitive association separately.

## Data and distribution boundary

No participant records, identifiers, individual predictions, source scans, model weights, credentials or signed thesis pages are included. A4/LEARN data must be obtained through the study's controlled access process and used under the applicable agreement. Local re-execution creates private intermediate files beside the requested output; do not upload those files. No repository publication or journal submission was performed. Read `DISTRIBUTION_TERMS.md` before redistributing code. Contact details and author approvals are in the submission package.

## Reviewer-2 additions (14 October 2026)

The primary fitted models, outer folds, IBS and concordance comparisons are unchanged.

- `aggregate_results/baseline_biomarkers.json`: available-case medians/IQRs and cell denominators. Plasma uses the source assay unit U/mL; displayed volume ratios are percentages of ICV.
- `pet_selection.json`: all 515 final-cohort image exclusions reconcile to 227 absent from the assembled input list and 288 nonfinite source arrays. These are local availability/processing reasons, not a complete inventory of the parent repository.
- `expert_support.json`: 45 refitted MRI experts, 564–566 people and 127–128 full-follow-up events each (49–63 three-year events).
- `brier_3year.json`: all 20 original contrasts evaluated at 1095.75 days. Forty thousand paired within-fold resamples; nominal intervals and a separate 20-contrast family. Every adjusted interval includes zero. These are post-hoc conditional intervals, not a correction for all development choices.
- `table2_precision.json`: nominal absolute IBS intervals and within-population IPA. Paired incremental intervals remain the appropriate comparison.
- `calibration_curves.json`: the existing weighted logistic calibration fit plus conditional pointwise bands over central observed-status risk support; no outcome-based recalibration of predictions.

For authorized participant-level reconstruction, run from this archive:

```text
python revision_analyses/reviewer2_analyses.py --repo PATH_TO_AUTHORIZED_RESEARCH_ROOT --output LOCAL_OUTPUT/results --task descriptive
python revision_analyses/reviewer2_analyses.py --repo PATH_TO_AUTHORIZED_RESEARCH_ROOT --output LOCAL_OUTPUT/results --task brier --resamples 40000
python revision_analyses/reviewer2_analyses.py --repo PATH_TO_AUTHORIZED_RESEARCH_ROOT --output LOCAL_OUTPUT/results --task precision
```

For `--task curves` or `--task all`, first copy the distributed `aggregate_results/calibration.json` into the output results folder; the code checks its parameters against a fresh fit. The script creates **private** input-hash receipts in the output's sibling `private` directory; never distribute that directory. It reads the prepared analysis/tau frames, original prediction cells, final model receipts, and the original PET input/membership records. All are controlled-access inputs. No CNN retraining or pooled OOF-stacking experiment is performed. The subsequent completed OOF experiment is distributed separately in `oof_stacking_extension`; this paragraph describes the original reviewer-2 scripts only.

The six v5 aggregate outputs were regenerated from this portable statistical implementation using authorized local inputs; all 2,846 compared numerical values matched exactly. The v5 receipt is separate from the retained v4 checks.


## Revision v6: completed OOF sensitivity
The separate source closure, seven complete aggregate contrasts and training-score variance diagnostic are included. The additional experiment does not replace original results. See `oof_stacking_extension/README.md` for commands, input restrictions and interpretive limits.


## Revision v7: absolute concordance precision and original training histories

The original point estimates, fitted models, primary paired contrasts and OOF IBS
contrasts are unchanged. `aggregate_results/absolute_concordance.json` contains
nominal conditional 95% intervals for absolute Uno concordance in all 13 Table 2
rows and 16 model entries accompanying the pooled-OOF sensitivity (including its
matched FP32 comparison arms). These use 2,000 participant resamples within outer
folds with fixed predictions and fixed training-derived censoring distributions.
The constant-risk null has concordance 0.5 by definition. All Table 2 draws were
estimable; all four tau OOF arms had 1,969 estimable draws. A draw is omitted if
any fold has zero IPCW comparable-pair support. These intervals do not test a
paired OOF concordance improvement, include retraining uncertainty, or provide
multiplicity-adjusted confidence for the full collection of models.

The weighted-pair implementation is checked against scikit-survival on tied
synthetic data, all observed folds, and actual-data duplicated-record resamples.
Table 2 also displays the already distributed absolute IPA intervals.

`aggregate_results/original_training_logs.json` contains 405 aggregate epoch
histories from the original MRI/PET training/selection runs. Only model labels,
training/selection counts, selected epochs, mean training loss and inner IBS are
exported. Participant membership, images, individual predictions and weights are
excluded. Logs establish recorded execution, not independent reproduction or
successful learning of a specific biological signal. No CNN was retrained.

For authorized reproduction from the root of this archive, use fresh output
directories; preserve the private input receipts locally:

```text
python revision_analyses/absolute_concordance.py --repo PATH_TO_AUTHORIZED_RESEARCH_ROOT --output LOCAL_OUTPUT/results
python revision_analyses/export_training_logs.py --repo PATH_TO_AUTHORIZED_RESEARCH_ROOT --output LOCAL_OUTPUT/results/original_training_logs.json
```

The OOF precision calculation additionally requires the completed local
`results/xyz_oof_stacking_v1/private/units/*_cells.json` artifacts. It consumes
those artifacts without refitting. Reconstruct them using the separate OOF
extension if they are absent. Do not redistribute the sibling private folder.
