## Supplementary material for "MRI and entorhinal tau PET for three-year risk prediction in preclinical Alzheimer’s disease": Analysis code and aggregate data: README.md

Additional post-hoc analyses, 24 October 2026. Original archive members remain byte-identical. Aggregate JSON files contain no participant records. Executed scripts are exact local source copies and require the authorized original repository/data mappings described in their configuration; they are not a generic self-contained external-data reconstruction. No private cells, inputs, fitted weights, individual membership hashes, scans or deformation maps are distributed. Synthetic trainer execution does not reproduce A4 training. The original reconstruction entry and environment documentation remain applicable. All new comparison families are exploratory and conditional on development.
