## Supplementary material for "MRI and entorhinal tau PET for three-year risk prediction in preclinical Alzheimer’s disease": Analysis code and aggregate data: atomic_io.py

```
from __future__ import annotations

import json
import os
import tempfile
from pathlib import Path
from typing import Any


def atomic_write_bytes(path: str | Path, payload: bytes) -> Path:
    target = Path(path)
    target.parent.mkdir(parents=True, exist_ok=True)
    descriptor, temporary = tempfile.mkstemp(
        prefix=f".{target.name}.", suffix=".tmp", dir=str(target.parent)
    )
    try:
        with os.fdopen(descriptor, "wb") as handle:
            handle.write(payload)
            handle.flush()
            os.fsync(handle.fileno())
        os.replace(temporary, target)
    finally:
        if os.path.exists(temporary):
            os.unlink(temporary)
    return target


def atomic_write_json(path: str | Path, payload: Any) -> Path:
    encoded = json.dumps(
        payload, ensure_ascii=False, indent=2, sort_keys=True, separators=(",", ": ")
    ).encode("utf-8") + b"\n"
    return atomic_write_bytes(path, encoded)


def read_json(path: str | Path) -> Any:
    return json.loads(Path(path).read_text(encoding="utf-8"))


def atomic_write_parquet(path: str | Path, frame: Any) -> Path:
    """Write a pandas-compatible frame without exposing a partial parquet."""

    target = Path(path)
    target.parent.mkdir(parents=True, exist_ok=True)
    descriptor, temporary = tempfile.mkstemp(
        prefix=f".{target.name}.", suffix=".tmp.parquet", dir=str(target.parent)
    )
    os.close(descriptor)
    try:
        frame.to_parquet(temporary, index=False)
        with open(temporary, "r+b") as handle:
            os.fsync(handle.fileno())
        os.replace(temporary, target)
    finally:
        if os.path.exists(temporary):
            os.unlink(temporary)
    return target
```
