## Supplementary material for "MRI and entorhinal tau PET for three-year risk prediction in preclinical Alzheimer’s disease": Analysis code and aggregate data: constants.py

```
from __future__ import annotations

ARTIFACT_STATUSES = frozenset(
    {"NOT_STARTED", "RUNNING", "COMPLETED", "FAILED", "BLOCKED", "CANCELLED"}
)
SCIENCE_GATE_STATUSES = frozenset({"NOT_EVALUATED", "PASS", "FAIL", "BLOCKED"})
CLAIM_STATUSES = frozenset(
    {"NO_CLAIM", "TECHNICAL_ONLY", "EXPLORATORY", "INTERNAL_ONLY", "EXTERNALLY_VALIDATED"}
)
BRANCHES = frozenset({"amyloid", "tau", "paired_at", "shared"})

TRACER_TO_BRANCH = {"FBP": "amyloid", "FTP": "tau"}

PIPELINE_STAGES = (
    "INIT",
    "PREFLIGHT_DONE",
    "MANIFEST_LOCKED",
    "PREPROCESSING_DONE",
    "QC_PASSED",
    "ENDPOINTS_LOCKED",
    "SPLITS_LOCKED",
    "LOCAL_HPO_DONE",
    "MODEL_CONFIGS_LOCKED",
    "OUTER_EVALUATION_DONE",
    "EXTERNAL_PENDING",
    "EXTERNAL_DONE",
    "REPORTS_DONE",
    "FINALIZED",
)
```
