## Supplementary material for "MRI and entorhinal tau PET for three-year risk prediction in preclinical Alzheimer’s disease": Analysis code and aggregate data: endpoint_builder.py

```
from __future__ import annotations

import hashlib
import math
import os
import tempfile
from collections import Counter
from numbers import Real
from pathlib import Path
from typing import Any, Iterable

import pandas as pd

from .atomic_io import atomic_write_json, read_json
from .contracts import sha256_mapping


class EndpointBuildError(ValueError):
    """Raised when a future endpoint cannot be frozen without privacy or membership defects."""


PRIVATE_ENDPOINT_FIELDS = frozenset(
    {"raw_path", "source_subject_id", "BID", "SUBSTUDY", "sidecar_path"}
)


def endpoint_contract_path(output_root: str | Path, branch: str) -> Path:
    if branch not in {"amyloid", "tau", "paired_at"}:
        raise EndpointBuildError(f"UNSUPPORTED_ENDPOINT_BRANCH:{branch}")
    return Path(output_root) / "endpoints" / f"{branch}_endpoint_contract.json"


def treatment_active_value(value: object) -> float | str:
    text = "" if value is None else str(value).strip().upper()
    if not text or text in {"NA", "N/A", "UNKNOWN", "NONE"}:
        return ""
    if "PLACEBO" in text:
        return 0.0
    if "SOLANEZUMAB" in text or "ACTIVE" in text or "TREATMENT" in text:
        return 1.0
    return ""


def compatibility_endpoint_config(config: dict[str, Any]) -> dict[str, Any]:
    endpoint = config["endpoint"]
    validation = config["validation"]
    return {
        "inputs": {
            "tau_primary_suvr_column": "suvr_persi",
            "tau_sensitivity_suvr_column": "suvr_crus",
            "tau_unavailable_suvr_column": "suvr_cer",
            "tau_scan_analyzed_required": "Yes",
            "tau_ligand_required": "Flortaucipir",
        },
        "endpoint": {
            "primary_name": endpoint["primary_name"],
            "event_definition": "first post-PET CDR increase confirmed by the next visit",
            "index_date_rule": "max(first analyzed FTP scan date, selected baseline CDR date)",
            "forbidden_label_sources": endpoint["forbidden_label_sources"],
            "baseline_tau_to_cdr_window_days": endpoint["pet_to_baseline_window_days"],
            "followup_window_days": endpoint["followup_window_days"],
            "baseline_cdr_required": endpoint["baseline_cdr_required"],
            "event_time_rule": endpoint["event_time_rule"],
        },
        "validation": {
            "min_total_events": validation["minimum_total_events"],
            "min_events_per_heldout_arm": validation[
                "minimum_events_per_treatment_arm"
            ],
        },
    }


def sha256_file(path: str | Path) -> str:
    digest = hashlib.sha256()
    with Path(path).open("rb") as handle:
        for chunk in iter(lambda: handle.read(1024 * 1024), b""):
            digest.update(chunk)
    return digest.hexdigest()


def load_first_amyloid_scans(
    source_rows: Iterable[dict[str, Any]],
) -> tuple[dict[tuple[str, str], dict[str, Any]], dict[str, Any]]:
    from scripts.build_method_y_tau_progression import norm, safe_float, subject_key

    groups: dict[tuple[tuple[str, str], str, str, float], dict[str, Any]] = {}
    counts: Counter[str] = Counter()
    total = 0
    for source in source_rows:
        total += 1
        ligand = norm(source.get("ligand"))
        analyzed = norm(source.get("scan_analyzed"))
        if ligand.casefold() != "florbetapir":
            counts["rejected_non_fbp_rows"] += 1
            continue
        if analyzed.casefold() != "yes":
            counts["rejected_not_analyzed_rows"] += 1
            continue
        scan_date = safe_float(source.get("scan_date_DAYS_T0"))
        key = subject_key(source)
        if scan_date is None or not key[0] or not key[1]:
            counts["rejected_missing_key_or_date_rows"] += 1
            continue
        viscode = norm(source.get("VISCODE"))
        scan_number = norm(source.get("scan_number"))
        group_key = (key, viscode, scan_number, scan_date)
        group = groups.setdefault(
            group_key,
            {
                "subject_key": key,
                "viscode": viscode,
                "scan_number": scan_number,
                "scan_date": scan_date,
                "regions": {},
            },
        )
        region = norm(source.get("brain_region"))
        if region:
            group["regions"][region] = {
                column: safe_float(source.get(column))
                for column in ("suvr_cer", "suvr_persi", "suvr_crus")
            }

    first: dict[tuple[str, str], dict[str, Any]] = {}
    for group in groups.values():
        key = group["subject_key"]
        order = (group["scan_date"], group["viscode"], group["scan_number"])
        if key not in first or order < (
            first[key]["scan_date"],
            first[key]["viscode"],
            first[key]["scan_number"],
        ):
            first[key] = group
    audit = {
        "tracer": "FBP",
        "source_rows": total,
        "eligible_scan_groups": len(groups),
        "first_analyzed_fbp_subjects": len(first),
        **dict(counts),
    }
    for key in (
        "rejected_non_fbp_rows",
        "rejected_not_analyzed_rows",
        "rejected_missing_key_or_date_rows",
    ):
        audit.setdefault(key, 0)
    return first, audit


def build_amyloid_endpoint_rows(
    first_amyloid: dict[tuple[str, str], dict[str, Any]],
    subject_rows: list[dict[str, Any]],
    cdr_rows: list[dict[str, Any]],
    pacc_rows: list[dict[str, Any]],
    config: dict[str, Any],
) -> tuple[list[dict[str, Any]], dict[str, Any]]:
    from scripts.build_method_y_tau_progression import (
        add_numeric,
        detect_sustained_event,
        index_rows,
        norm,
        patient_hash_for_key,
        safe_float,
        select_baseline_cdr,
        selected_pacc_row,
        sorted_cdr_rows,
        subject_key,
    )

    endpoint = config["endpoint"]
    subject_by_key = {subject_key(row): row for row in subject_rows}
    cdr_by_key = {key: sorted_cdr_rows(rows) for key, rows in index_rows(cdr_rows).items()}
    pacc_by_key = index_rows(pacc_rows)
    allowed_cohorts = {"A4", "LEARN"}
    exclusions: Counter[str] = Counter()
    excluded_cohorts: Counter[str] = Counter()
    output: list[dict[str, Any]] = []
    for key, scan in sorted(first_amyloid.items(), key=lambda item: patient_hash_for_key(item[0])):
        source_cohort = str(key[0]).upper()
        if source_cohort not in allowed_cohorts:
            excluded_cohorts[source_cohort] += 1
            continue
        subject = subject_by_key.get(key)
        if subject is None:
            exclusions["missing_subjinfo"] += 1
            continue
        centiloid = safe_float(subject.get("AMYLCENT"))
        if centiloid is None:
            exclusions["missing_continuous_centiloid"] += 1
            continue
        series = cdr_by_key.get(key, [])
        baseline, gap = select_baseline_cdr(
            series,
            float(scan["scan_date"]),
            float(endpoint["pet_to_baseline_window_days"]),
        )
        if baseline is None:
            exclusions["missing_baseline_cdr_within_window"] += 1
            continue
        if float(baseline["_cdglobal"]) != float(endpoint["baseline_cdr_required"]):
            exclusions["baseline_cdr_not_zero"] += 1
            continue
        index_date = max(float(scan["scan_date"]), float(baseline["_date"]))
        followups = [
            row
            for row in series
            if index_date < float(row["_date"]) <= index_date + float(endpoint["followup_window_days"])
        ]
        if not followups:
            exclusions["no_post_index_cdr_followup"] += 1
            continue
        has_event, event_date = detect_sustained_event(
            followups,
            event_time_rule=str(endpoint["event_time_rule"]),
        )
        observed_time = (
            float(event_date) - index_date
            if has_event and event_date is not None
            else min(
                float(endpoint["followup_window_days"]),
                float(followups[-1]["_date"]) - index_date,
            )
        )
        if observed_time <= 0:
            exclusions["nonpositive_observed_time"] += 1
            continue
        pacc = selected_pacc_row(pacc_by_key.get(key, []), str(scan["viscode"]))
        composite = scan["regions"].get("Composite_Summary", {})
        row: dict[str, Any] = {
            "patient_hash": patient_hash_for_key(key),
            "cohort": source_cohort,
            "treatment_arm": norm(subject.get("TX")) or "NA",
            "treatment_active": treatment_active_value(subject.get("TX")),
            "baseline_gap_days_abs": round(float(gap or 0.0), 6),
            "index_source": "max_fbp_scan_and_baseline_cdr_dates",
            "event": int(has_event),
            "time_days": round(float(observed_time), 6),
            "censoring_rule": "event_time" if has_event else "right_censored",
            "followup_cdr_visits": len(followups),
            "baseline_cdglobal": float(baseline["_cdglobal"]),
            "baseline_cdrsb": "" if baseline.get("_cdrsb") is None else float(baseline["_cdrsb"]),
            "baseline_amyloid_centiloid": centiloid,
            "global_amyloid_suvr_persi": "" if composite.get("suvr_persi") is None else float(composite["suvr_persi"]),
            "uses_raw_identifier": False,
            "uses_raw_path": False,
        }
        add_numeric(row, "age", subject.get("AGEYR"))
        sex = norm(subject.get("SEX"))
        row["sex_binary"] = 1.0 if sex in {"2", "M", "Male", "male"} else 0.0 if sex else ""
        add_numeric(row, "education_years", subject.get("EDCCNTU"))
        carrier = safe_float(subject.get("AAPOEGNPRSNFLG"))
        if carrier is None:
            carrier = safe_float(subject.get("APOEGNPRSNFLG"))
        row["apoe4_carrier"] = "" if carrier is None else carrier
        for output_name, source_name in {
            "baseline_pacc_raw": "PACC.raw",
            "baseline_pacc_change": "PACC",
            "baseline_fctotal96": "FCTOTAL96",
            "baseline_ldeltotal": "LDELTOTAL",
            "baseline_digittotal": "DIGITTOTAL",
            "baseline_mmscore": "MMSCORE",
        }.items():
            add_numeric(row, output_name, pacc.get(source_name) if pacc else None)
        output.append(row)
    output.sort(key=lambda row: str(row["patient_hash"]))
    audit = {
        "status": "COMPLETED",
        "tracer": "FBP",
        "development_cohort": "A4",
        "internal_transport_cohort": "LEARN",
        "eligible_rows": len(output),
        "events": sum(int(row["event"]) for row in output),
        "cohort_counts": dict(Counter(str(row["cohort"]) for row in output)),
        "event_counts_by_cohort": dict(
            Counter(str(row["cohort"]) for row in output if int(row["event"]) == 1)
        ),
        "exclusions": dict(exclusions),
        "excluded_cohorts": dict(excluded_cohorts),
        "forbidden_label_sources_not_used": endpoint["forbidden_label_sources"],
        "same_pet_derived_target_used": False,
        "treatment_structure": "active_vs_placebo_covariate",
    }
    return output, audit


def build_amyloid_endpoint_from_sources(
    *, config: dict[str, Any], output_root: str | Path
) -> dict[str, Any]:
    from scripts.build_method_y_tau_progression import read_csv_rows

    raw_root = Path(config["paths"]["raw_root"])
    sources = {
        "amyloid_suvr_csv": raw_root / config["clinical_sources"]["amyloid_suvr"],
        "cdr_csv": raw_root / config["clinical_sources"]["cdr"],
        "pacc_csv": raw_root / config["clinical_sources"]["pacc"],
        "subjinfo_csv": raw_root / config["clinical_sources"]["subject_info"],
    }
    missing = [name for name, path in sources.items() if not path.is_file()]
    if missing:
        raise EndpointBuildError(f"MISSING_ENDPOINT_SOURCES:{missing}")
    source_hashes = {name: sha256_file(path) for name, path in sources.items()}
    endpoint_definition = {
        "primary_name": config["endpoint"]["primary_name"],
        "tracer": "FBP",
        "predictor": "continuous_centiloid",
        "target_source": "future_sustained_cdr_global_progression",
        "event_time_rule": config["endpoint"]["event_time_rule"],
        "baseline_cdr_required": config["endpoint"]["baseline_cdr_required"],
        "pet_to_baseline_window_days": config["endpoint"]["pet_to_baseline_window_days"],
        "followup_window_days": config["endpoint"]["followup_window_days"],
        "development_cohort": "A4",
        "internal_transport_cohort": "LEARN",
        "forbidden_label_sources": config["endpoint"]["forbidden_label_sources"],
        "treatment_structure": "active_vs_placebo_covariate",
        "same_pet_derived_target_used": False,
    }
    output_directory = Path(output_root) / "endpoints"
    contract_path = endpoint_contract_path(output_root, "amyloid")
    summary_path = output_directory / "amyloid_endpoint_summary.json"
    if contract_path.exists():
        existing = read_json(contract_path)
        if existing.get("source_hashes") != source_hashes:
            raise EndpointBuildError("LOCKED_AMYLOID_ENDPOINT_SOURCE_HASH_MISMATCH")
        if existing.get("endpoint_definition") != endpoint_definition:
            raise EndpointBuildError("LOCKED_AMYLOID_ENDPOINT_DEFINITION_MISMATCH")
        stored = output_directory / str(existing.get("endpoint_path", ""))
        if not stored.is_file() or sha256_file(stored) != existing.get("endpoint_sha256"):
            raise EndpointBuildError("LOCKED_AMYLOID_ENDPOINT_ARTIFACT_HASH_MISMATCH")
        summary = read_json(summary_path) if summary_path.exists() else {"contract": existing}
        summary["status"] = "ENDPOINT_LOCKED_REUSED"
        return summary

    first, source_audit = load_first_amyloid_scans(read_csv_rows(sources["amyloid_suvr_csv"]))
    rows, endpoint_audit = build_amyloid_endpoint_rows(
        first,
        read_csv_rows(sources["subjinfo_csv"]),
        read_csv_rows(sources["cdr_csv"]),
        read_csv_rows(sources["pacc_csv"]),
        config,
    )
    contract = write_locked_endpoint(
        rows,
        output_path=output_directory / "amyloid_progression_endpoint.parquet",
        contract_path=contract_path,
        source_hashes=source_hashes,
        endpoint_definition=endpoint_definition,
    )
    summary = {
        "status": "ENDPOINT_LOCKED",
        "contract": contract,
        "amyloid_source_audit": source_audit,
        "endpoint_audit": endpoint_audit,
        "raw_identifiers_exported": False,
        "raw_paths_exported": False,
    }
    atomic_write_json(summary_path, summary)
    return summary


def build_paired_at_endpoint_rows(
    first_amyloid: dict[tuple[str, str], dict[str, Any]],
    first_tau: dict[tuple[str, str], dict[str, Any]],
    subject_rows: list[dict[str, Any]],
    cdr_rows: list[dict[str, Any]],
    pacc_rows: list[dict[str, Any]],
    config: dict[str, Any],
) -> tuple[list[dict[str, Any]], dict[str, Any], list[str]]:
    from scripts.build_method_y_tau_progression import build_label_rows, patient_hash_for_key

    window = float(config["branches"]["paired_at"]["scan_window_days"])
    combined: dict[tuple[str, str], dict[str, Any]] = {}
    gap_by_hash: dict[str, float] = {}
    excluded_outside = 0
    for key in sorted(set(first_amyloid).intersection(first_tau)):
        amyloid = first_amyloid[key]
        tau = first_tau[key]
        gap = abs(float(amyloid["scan_date"]) - float(tau["scan_date"]))
        if gap > window:
            excluded_outside += 1
            continue
        later_is_amyloid = float(amyloid["scan_date"]) >= float(tau["scan_date"])
        combined[key] = {
            **tau,
            "scan_date": max(float(amyloid["scan_date"]), float(tau["scan_date"])),
            "viscode": amyloid["viscode"] if later_is_amyloid else tau["viscode"],
        }
        gap_by_hash[patient_hash_for_key(key)] = gap
    if not combined:
        return [], {
            "status": "BLOCKED_NO_PAIRED_AT_WITHIN_WINDOW",
            "paired_within_window": 0,
            "excluded_outside_scan_window": excluded_outside,
            "time_zero_after_both_pet_scans": True,
        }, []
    compatibility = compatibility_endpoint_config(config)
    rows, endpoint_audit, region_features = build_label_rows(
        combined,
        subject_rows,
        cdr_rows,
        pacc_rows,
        compatibility,
    )
    for row in rows:
        row["paired_fbp_ftp_gap_days"] = float(gap_by_hash[str(row["patient_hash"])])
        row["index_source"] = "max_fbp_ftp_and_baseline_cdr_dates"
        row["treatment_active"] = treatment_active_value(row.get("treatment_arm"))
    audit = {
        **endpoint_audit,
        "paired_within_window": len(combined),
        "paired_endpoint_rows": len(rows),
        "excluded_outside_scan_window": excluded_outside,
        "scan_window_days": window,
        "time_zero_after_both_pet_scans": True,
    }
    return rows, audit, region_features


def build_paired_at_endpoint_from_sources(
    *, config: dict[str, Any], output_root: str | Path
) -> dict[str, Any]:
    from scripts.build_method_y_tau_progression import (
        load_first_tau_scans,
        read_csv_rows,
    )

    raw_root = Path(config["paths"]["raw_root"])
    sources = {
        "amyloid_suvr_csv": raw_root / config["clinical_sources"]["amyloid_suvr"],
        "tau_suvr_csv": raw_root / config["clinical_sources"]["tau_suvr"],
        "cdr_csv": raw_root / config["clinical_sources"]["cdr"],
        "pacc_csv": raw_root / config["clinical_sources"]["pacc"],
        "subjinfo_csv": raw_root / config["clinical_sources"]["subject_info"],
    }
    missing = [name for name, path in sources.items() if not path.is_file()]
    if missing:
        raise EndpointBuildError(f"MISSING_PAIRED_AT_SOURCES:{missing}")
    source_hashes = {name: sha256_file(path) for name, path in sources.items()}
    endpoint_definition = {
        "branch": "paired_at",
        "tracers": ["FBP", "FTP"],
        "scan_window_days": config["branches"]["paired_at"]["scan_window_days"],
        "time_zero_rule": "max_fbp_ftp_and_baseline_cdr_dates",
        "event_time_rule": config["endpoint"]["event_time_rule"],
        "followup_window_days": config["endpoint"]["followup_window_days"],
        "treatment_structure": "active_vs_placebo_covariate",
        "same_pet_derived_target_used": False,
    }
    output_directory = Path(output_root) / "endpoints"
    contract_path = endpoint_contract_path(output_root, "paired_at")
    summary_path = output_directory / "paired_at_endpoint_summary.json"
    if contract_path.exists():
        existing = read_json(contract_path)
        if existing.get("source_hashes") != source_hashes:
            raise EndpointBuildError("LOCKED_PAIRED_AT_SOURCE_HASH_MISMATCH")
        if existing.get("endpoint_definition") != endpoint_definition:
            raise EndpointBuildError("LOCKED_PAIRED_AT_DEFINITION_MISMATCH")
        stored = output_directory / str(existing.get("endpoint_path", ""))
        if not stored.is_file() or sha256_file(stored) != existing.get("endpoint_sha256"):
            raise EndpointBuildError("LOCKED_PAIRED_AT_ARTIFACT_HASH_MISMATCH")
        summary = read_json(summary_path) if summary_path.exists() else {"contract": existing}
        summary["status"] = "ENDPOINT_LOCKED_REUSED"
        return summary
    first_amyloid, amyloid_audit = load_first_amyloid_scans(
        read_csv_rows(sources["amyloid_suvr_csv"])
    )
    first_tau, tau_audit = load_first_tau_scans(
        sources["tau_suvr_csv"], compatibility_endpoint_config(config)
    )
    rows, endpoint_audit, region_features = build_paired_at_endpoint_rows(
        first_amyloid,
        first_tau,
        read_csv_rows(sources["subjinfo_csv"]),
        read_csv_rows(sources["cdr_csv"]),
        read_csv_rows(sources["pacc_csv"]),
        config,
    )
    contract = write_locked_endpoint(
        rows,
        output_path=output_directory / "paired_at_progression_endpoint.parquet",
        contract_path=contract_path,
        source_hashes=source_hashes,
        endpoint_definition=endpoint_definition,
    )
    summary = {
        "status": "ENDPOINT_LOCKED",
        "contract": contract,
        "endpoint_audit": endpoint_audit,
        "amyloid_source_audit": amyloid_audit,
        "tau_source_audit": tau_audit,
        "regional_feature_count": len(region_features),
        "raw_identifiers_exported": False,
        "raw_paths_exported": False,
    }
    atomic_write_json(summary_path, summary)
    return summary


def write_locked_endpoint(
    rows: Iterable[dict[str, Any]],
    *,
    output_path: str | Path,
    contract_path: str | Path,
    source_hashes: dict[str, str],
    endpoint_definition: dict[str, Any],
) -> dict[str, Any]:
    materialized = [dict(row) for row in rows]
    if not materialized:
        raise EndpointBuildError("EMPTY_ENDPOINT")
    offenders = sorted(
        {field for row in materialized for field in PRIVATE_ENDPOINT_FIELDS if field in row}
    )
    if offenders:
        raise EndpointBuildError(f"PRIVATE_ENDPOINT_FIELD_FORBIDDEN:{offenders}")
    patient_hashes = [row.get("patient_hash") for row in materialized]
    if any(
        not isinstance(value, str) or not value.strip()
        for value in patient_hashes
    ):
        raise EndpointBuildError("PATIENT_HASH_REQUIRED")
    normalized_hashes = [value.strip() for value in patient_hashes]
    if len(set(normalized_hashes)) != len(normalized_hashes):
        raise EndpointBuildError("DUPLICATE_ENDPOINT_SUBJECT")
    for row, patient_hash in zip(materialized, normalized_hashes, strict=True):
        event = row.get("event")
        if (
            isinstance(event, bool)
            or not isinstance(event, Real)
            or not math.isfinite(float(event))
            or float(event) not in {0.0, 1.0}
        ):
            raise EndpointBuildError("BINARY_EVENT_REQUIRED")
        observed_time = row.get("time_days")
        if (
            isinstance(observed_time, bool)
            or not isinstance(observed_time, Real)
            or not math.isfinite(float(observed_time))
            or float(observed_time) <= 0.0
        ):
            raise EndpointBuildError("POSITIVE_OBSERVED_TIME_REQUIRED")
        row["patient_hash"] = patient_hash
        row["event"] = int(event)
        row["time_days"] = float(observed_time)

    target = Path(output_path)
    target.parent.mkdir(parents=True, exist_ok=True)
    frame = pd.DataFrame(materialized).sort_values("patient_hash")
    storage_format = "parquet"
    parquet_status = "AVAILABLE"
    stored_target = target
    descriptor, temporary_name = tempfile.mkstemp(
        prefix=f".{target.name}.", suffix=".tmp.parquet", dir=str(target.parent)
    )
    os.close(descriptor)
    temporary = Path(temporary_name)
    try:
        try:
            frame.to_parquet(temporary, index=False)
        except ImportError:
            storage_format = "csv_fallback"
            parquet_status = "BLOCKED_PARQUET_ENGINE_UNAVAILABLE"
            stored_target = target.with_suffix(".csv")
            temporary.unlink(missing_ok=True)
            descriptor, temporary_name = tempfile.mkstemp(
                prefix=f".{stored_target.name}.", suffix=".tmp.csv", dir=str(target.parent)
            )
            os.close(descriptor)
            temporary = Path(temporary_name)
            frame.to_csv(temporary, index=False, encoding="utf-8", lineterminator="\n")
        os.replace(temporary, stored_target)
    finally:
        temporary.unlink(missing_ok=True)
    endpoint_sha256 = sha256_file(stored_target)
    contract = {
        "schema_version": "1.0",
        "locked": True,
        "row_count": len(materialized),
        "event_count": sum(row["event"] for row in materialized),
        "endpoint_sha256": endpoint_sha256,
        "endpoint_path": stored_target.name,
        "storage_format": storage_format,
        "parquet_status": parquet_status,
        "source_hashes": dict(sorted(source_hashes.items())),
        "endpoint_definition": endpoint_definition,
    }
    contract["contract_sha256"] = sha256_mapping(contract)
    atomic_write_json(contract_path, contract)
    return contract


def build_tau_endpoint_from_sources(
    *, config: dict[str, Any], output_root: str | Path
) -> dict[str, Any]:
    from scripts.build_method_y_tau_progression import (
        build_label_rows,
        load_first_tau_scans,
        read_csv_rows,
    )

    raw_root = Path(config["paths"]["raw_root"])
    sources = {
        "tau_suvr_csv": raw_root / config["clinical_sources"]["tau_suvr"],
        "cdr_csv": raw_root / config["clinical_sources"]["cdr"],
        "pacc_csv": raw_root / config["clinical_sources"]["pacc"],
        "subjinfo_csv": raw_root / config["clinical_sources"]["subject_info"],
    }
    missing = [name for name, path in sources.items() if not path.is_file()]
    if missing:
        raise EndpointBuildError(f"MISSING_ENDPOINT_SOURCES:{missing}")
    source_hashes = {name: sha256_file(path) for name, path in sources.items()}
    endpoint_definition = {
        "primary_name": "sustained_cdr_global_progression",
        "event_time_rule": config["endpoint"]["event_time_rule"],
        "baseline_cdr_required": config["endpoint"]["baseline_cdr_required"],
        "pet_to_baseline_window_days": config["endpoint"][
            "pet_to_baseline_window_days"
        ],
        "followup_window_days": config["endpoint"]["followup_window_days"],
        "forbidden_label_sources": config["endpoint"]["forbidden_label_sources"],
        "treatment_structure": "active_vs_placebo_covariate",
    }
    output_directory = Path(output_root) / "endpoints"
    contract_path = endpoint_contract_path(output_root, "tau")
    summary_path = output_directory / "tau_endpoint_summary.json"
    if contract_path.exists():
        existing = read_json(contract_path)
        if existing.get("source_hashes") != source_hashes:
            raise EndpointBuildError("LOCKED_ENDPOINT_SOURCE_HASH_MISMATCH")
        if existing.get("endpoint_definition") != endpoint_definition:
            raise EndpointBuildError("LOCKED_ENDPOINT_DEFINITION_MISMATCH")
        stored = output_directory / str(existing.get("endpoint_path", ""))
        if not stored.is_file() or sha256_file(stored) != existing.get("endpoint_sha256"):
            raise EndpointBuildError("LOCKED_ENDPOINT_ARTIFACT_HASH_MISMATCH")
        summary = read_json(summary_path) if summary_path.exists() else {"contract": existing}
        summary["status"] = "ENDPOINT_LOCKED_REUSED"
        return summary

    compatibility_config = compatibility_endpoint_config(config)
    first_tau, tau_audit = load_first_tau_scans(
        sources["tau_suvr_csv"], compatibility_config
    )
    rows, endpoint_audit, region_features = build_label_rows(
        first_tau,
        read_csv_rows(sources["subjinfo_csv"]),
        read_csv_rows(sources["cdr_csv"]),
        read_csv_rows(sources["pacc_csv"]),
        compatibility_config,
    )
    for row in rows:
        row["treatment_active"] = treatment_active_value(row.get("treatment_arm"))
    output = output_directory / "tau_progression_endpoint.parquet"
    contract = write_locked_endpoint(
        rows,
        output_path=output,
        contract_path=contract_path,
        source_hashes=source_hashes,
        endpoint_definition=endpoint_definition,
    )
    summary = {
        "status": "ENDPOINT_LOCKED",
        "contract": contract,
        "tau_source_audit": tau_audit,
        "endpoint_audit": endpoint_audit,
        "regional_feature_count": len(region_features),
        "raw_identifiers_exported": False,
        "raw_paths_exported": False,
    }
    atomic_write_json(summary_path, summary)
    return summary
```
