## Supplementary material for "MRI and entorhinal tau PET for three-year risk prediction in preclinical Alzheimer’s disease": Analysis code and aggregate data: README.txt

Current/ contains the 27-November manuscript reporting re-evaluation. Main comparison intervals use K=9 per metric and K=18 across both metrics. Historical/ retains the preceding supporting-analysis software and numerical outputs with their own stated families; it is not an independent replication and does not override Current/. No participant scans, predictions, private membership or model weights are distributed.

To reconstruct numerical comparisons, authorized users must supply the exact governed source data/derived inputs described by Historical/ and the source scripts. analysis.py supplies the 26-November CFI/panel models; review_analysis.py verifies that their point estimates agree, then computes current intervals/calibration. review_displays.py reproduces figures from aggregate data without restricted inputs. Required packages include numpy, pandas, scipy, matplotlib, statsmodels, scikit-survival, scikit-learn, threadpoolctl, nibabel and python-docx; image training additionally requires the recorded torch/CUDA environment. Relative code import paths and governed-data locations must match or be explicitly configured; this is not an unrestricted turnkey clinical predictor.

The source A4 DUA governs authorized reconstruction. No raw A4 redistribution license is granted. Third-party source notices in Historical/ remain in force. The cohort is internally evaluated and all claims remain POST_HOC_INTERNAL_EXPLORATORY.


Distribution note, 13 December 2026. This copy omits obsolete editorial service instructions. The original dates, scientific decisions and results are unchanged.
The two current planning documents are distribution copies. The execution receipt keeps the input digests from the original run. The historical review label and directory are normalized to review_revision_20261024. Map the corresponding authorized project folder under thesis-workspace/review_revision_20261024 when replaying the historical code. The historical manifests describe the distribution copies. All numerical output files and run receipts are byte-identical to their source files.

Preprint distribution, 13 December 2026
The dated analysis notes are scientific extracts of the original project plans. Non-scientific editorial and file management notes have been omitted. See Supplement 3. Original execution receipts retain their historical hashes. In the historical scripts, five local paths now resolve from the Historical folder after extraction. The separate historical bibliography utility needs the original private editorial folder via A4_EDITORIAL_HISTORY and is not required for numerical analyses. Controlled study data remain subject to the A4 agreement. The stored analysis outputs are unchanged.
